# New Patient Assignments and Timeliness of Ongoing Emergency Department Care

**DOI:** 10.64898/2026.12.27.26371401

**Authors:** Carl Preiksaitis, Agnideep Aich, Liem M. Nguyen, Michael Losak, Rana Kabeer, Christian Rose

## Abstract

**Importance:** Two emergency physicians each have 8 patients. One received 3 in the past 30 minutes and the other none.

**Objective:** To assess timeliness and safety of ongoing care after new assignments.

**Design:** Retrospective cohort study from 2020 through 2025.

**Setting:** Three treatment zones in a California academic emergency department.

**Participants:** All eligible adult encounters with Emergency Severity Index level 2 or 3.

**Exposures:** Number of other patients newly assigned to the same attending in the preceding 30 minutes (0, 1, 2, or ≥3).

**Main Outcomes and Measures:** The primary outcome was disposition (a documented decision to discharge, admit, or transfer). Secondary outcomes included time to the next order or disposition after a result and 72-hour return with admission.

**Results:** The 150 195 encounters involved 92 043 patients (median age, 56 years [IQR, 38–71 years]; female sex in 84 735 encounters [56.4%]). Three or more recent assignments occurred during 58 876 encounters (39.2%). Adjusted 15-minute disposition probability was 6.23% with 3 or more recent assignments vs 6.73% with none (difference, −0.50 percentage points [95% CI, −0.69 to −0.31]). Among 25 983 encounters with a result awaiting action at the third assignment, 4.00 more patients per 100 had no order or disposition 30 minutes later (95% CI, 2.99–5.02). This difference narrowed to 0.64 per 100 at 2 hours (95% CI, −0.19 to 1.46). A separate comparison during periods without new assignments, 60 to 30 minutes before the third assignment, showed no clear difference in 5644 eligible encounters (−0.25 per 100 [95% CI, −2.13 to 1.63]). After critical results, probabilities of no action within 60 minutes were 18.9% vs 16.9% (difference, 2.02 points [95% CI, −1.62 to 5.65]). Return with admission did not clearly differ (0.08 points [95% CI, −0.19 to 0.34]). Assignment spacing showed no clear association at equal 2-hour volumes. Future assignments were associated with both timeliness outcomes, suggesting residual confounding.

**Conclusions and Relevance:** At similar active patient counts, recent assignments were associated with modest, transient delays, particularly for patients awaiting action after results. Safety outcomes did not clearly differ. Estimates for critical results were imprecise. Assignment timing may complement patient census in measuring workload.

**Key Points:** *QUESTION:* After an emergency physician receives several new patients, is care slower for that physician’s other patients?

*FINDINGS:* In this cohort study of 150 195 encounters, the adjusted 15-minute probability of a disposition decision was 6.23% after 3 or more new assignments in 30 minutes vs 6.73% after none. Among patients with a result awaiting action, 4 more per 100 were still waiting after 30 minutes, a difference that narrowed by 2 hours.

*MEANING:* Recent assignments were associated with small, short-lived differences in the timeliness of care for a physician’s other patients, without clear differences in safety outcomes.

## Introduction

Two emergency physicians each have 8 patients. One received 3 new patients in the past 30 minutes and must fit their initial evaluations into ongoing care. The other received none.

Emergency physicians frequently switch tasks.^1–3^ Emergency department (ED) crowding is associated with delays in analgesia and antibiotic treatment.^4–7^ Clinicians adapt to workload by changing when they initiate tasks and how they allocate effort.^8–12^ Deferred tasks may compete for attention,^13,14^ and concurrent tasks may affect productivity.^15,16^

Active patient counts and patients seen per hour describe different aspects of physician workload.^17^ Prior studies have examined demand across shifts, rotational assignment, and selection from shared queues.^18–20^ Imhoff et al^21^ found that residents signed up for 23.7% of discharged patients in batches. Those patients spent 15.9 minutes longer in treatment rooms than patients selected individually. What happens to the patients the physician is already managing?

We examined whether recent assignments were associated with disposition decisions, actions after test results, and safety among patients already under care. We also examined how physicians’ electronic health record (EHR) activity shifted. We hypothesized that clustered assignments would be associated with slower care and tested whether spacing mattered at similar volumes.

## Methods

### Study Design and Setting

We studied ED encounters at an academic level I trauma center in California from January 1, 2020, through December 31, 2025. The Stanford University Institutional Review Board approved this retrospective cohort study and waived informed consent (protocol 69107). We used the Strengthening the Reporting of Observational Studies in Epidemiology (STROBE) guideline and its extension for routinely collected health data (RECORD).

Triage staff directed patients to a designated attending who typically recorded the assignment. We counted assignments across zones, including float shifts covering 2 zones.

### Participants and Data Sources

We linked encounters, team assignments, locations, orders, results, medications, EHR activity, and schedules (eMethods in the Supplement). We included adults with Emergency Severity Index level 2 or 3, rooming in a study zone, and an ED stay of 10 to 1440 minutes. We required a disposition after both rooming and attending assignment and no later than departure (eFigure 1 in the Supplement).

We initially analyzed all eligible encounters. After seeing those results, we prioritized attending-only encounters and then refined the staffing definition. We returned to all eligible encounters as primary to avoid selecting patients on the basis of subsequent staffing. eFigure 1 in the Supplement gives the estimate at each step.

We used recorded age, sex, race, and ethnicity to describe case mix and generalizability. The EHR did not indicate who reported race and ethnicity.

### Definitions of Assignment, Follow-up, and Workload

The first recorded attending assignment marked documented responsibility. We removed consecutive duplicates, resolved ties by event order, and retained brief assignments. A change in attending marked a handoff. Rooming began at the first waiting-for-physician status or, if absent, the first qualifying bed transfer.

We defined follow-up as observed time awaiting disposition from initial assignment. Intervals ended at the next quarter hour or earlier at handoff, disposition, departure, 24 hours after rooming, or study end. Follow-up could resume under the receiving attending. We retained partial intervals and measured predictors at interval start.

We defined exposure as the number of other patients newly assigned to the attending in the preceding 30 minutes, including assignments at interval start. Initial assignments counted for 30 minutes even after disposition or handoff. Handoffs did not count as new assignments.

We grouped counts as 0, 1, 2, or 3 or more, which clinicians may call a patient bolus. We chose 3 as the lowest count reached in at most 10% of disposition intervals.

We defined active census as the number of other assigned patients awaiting disposition. Both measures included patients regardless of study eligibility. We counted patients boarding after disposition separately.

### Outcomes

We used the earliest of 4 timestamps for disposition. These marked readiness for discharge, admission, or transfer, or the signing of an admission order.

We measured time from laboratory or imaging result posting to disposition or the next order entered by the current attending or a documented ED resident, fellow, or advanced practice provider. Either event could be unrelated to the result. Handoffs ended these periods. We initially counted only the attending’s orders and, after seeing those results, broadened the outcome in December 2026 because team members may act on results.

Critical results were the first laboratory result flagged as critical or imaging finding that radiology communicated to a clinician, identified from report text. In a masked review of 60 reports, 1 investigator confirmed a communication in all 41 that matched our rule and judged that 32 (78%) needed prompt ED action. The lead endpoint was no order or disposition within 60 minutes. Safety outcomes were return with admission within 72 hours, critical care within 24 hours of an admission decision, and death through day 7. These secondary analyses were specified after review of the primary findings and before examining associations between exposure and the additional outcomes. Exploratory analyses examined intravenous antibiotics, including in patients meeting adapted Adult Sepsis Event criteria.^22^

We measured active EHR time across each attending’s panel in 15-minute blocks in 2022 through 2025.^23^ Each block required scheduled coverage, a physician activity record that hour, and at least 1 established patient, defined as a patient under that attending for at least 30 minutes.

### Statistical Analysis

We fit piecewise exponential models with an offset for time at risk, attending-specific intercepts, and indicators for active census. We adjusted for care stage, case mix, waiting time, prior testing, shift, calendar time, zone, float coverage, handoff, departmental workload, and boarding. Result models included time since posting, number of posting times, and result types. We retained missing values as separate categories except for missing chief complaints, which we grouped with other complaints.

We estimated hazard ratios (HRs) with attending-clustered standard errors, a finite-sample correction, and 2-sided 95% CIs. For 15-minute probabilities, we required both exposure levels within groups sharing attending, active census, care stage, zone, and float coverage, which covered 81.5% of modeled disposition time. We converted fitted rates to probabilities holding other covariates fixed, weighted by time at risk, and refit models in 1000 bootstrap samples of attendings (eTable 1 in the Supplement).

Attending-only encounters had no documented ED resident, fellow, or advanced practice provider assignment through disposition, based on schedules and role histories. We examined these encounters and established patients separately and tested interactions with ED team participation, excluding uncertain affiliations (eTable 2 in the Supplement).

We varied calendar periods and clustering assumptions. Because attendings typically recorded their own assignments, we redated new patients by rooming or zone arrival. Separately, we redated follow-up, census, and exposure together (eTable 3 in the Supplement). We modeled successive assignment counts over 120 minutes, examined future assignments as a diagnostic for confounding,^24^ and adjusted for patient turnover (eTable 4 in the Supplement).

Among patients under the same attending for at least 2 hours, we held the 2-hour assignment count fixed and compared 3 or more assignments in the last 30 minutes with 1 or 2 (eTable 5 in the Supplement). We modeled EHR seconds per additional assignment and adjusted disposition estimates for patient-specific chart activity (eTables 6 and 7 in the Supplement).

We matched established patients at the third assignment, when the count first rose to 3 or more, to sampled times with no recent assignments. We followed them across handoffs and later assignments and estimated cumulative outcomes every 5 minutes for 2 hours, with simultaneous 95% confidence bands from 1000 attending resamples (eTables 8 and 9 in the Supplement).

To account for conditions shared across the department, we also compared patients of different attendings working at the same time. This model replaced calendar and departmental terms with an effect for each 15-minute period (eTable 10 in the Supplement). For critical results, linear risk models with attending effects estimated risk differences per additional assignment (the lead contrast) and for 3 or more recent assignments vs none (eTable 11 in the Supplement). We compared safety outcomes in the matched cohort and separately with exposure assessed once, 60 minutes after first assignment. For new patients, we modeled time from assignment to the first ED clinician order or disposition, capped at 120 minutes (eTables 12 and 13 in the Supplement).

We tested for preexisting differences in a separate matched comparison from 60 to 30 minutes before the third assignment (the false-start check). Neither group had new assignments during follow-up or the preceding 30 minutes. We also examined third assignments preceded by such quiet periods. We assessed eligibility separately at each start. We planned this check after seeing all other results and before running it (eTable 14 in the Supplement). We treated secondary analyses as exploratory without multiplicity adjustment. We used Google BigQuery and Python 3.12.11 (Python Software Foundation) with NumPy 2.5.4, pandas 3.0.6, and SciPy 1.18.1. OpenAI Codex and Anthropic Claude assisted with code development, execution, plotting, and verification.

## Results

### Study Population

Of 455 184 encounters, 150 195 involving 92 043 patients and 174 attendings contributed follow-up. Median age was 56 years (IQR, 38–71 years), and records indicated female sex in 84 735 encounters (56.4%) (Table 1).

**TABLE 1.** Encounter Characteristics by Recent Assignments at Initial Assignment.

| **Characteristic** | **All** | **0** | **1** | **2** | **≥3** |
|---|---|---|---|---|---|
| **Encounters, No.** | **150 195** | **66 734** | **53 196** | **21 448** | **8817** |
| Age, median (IQR), y | 56 (38–71) | 56 (38–72) | 56 (38–71) | 55 (37–71) | 55 (37–71) |
| Female sex, No. (%) | 84 735 (56.4) | 37 579 (56.3) | 29 885 (56.2) | 12 193 (56.8) | 5078 (57.6) |
| **Race, No. (%)** |  |  |  |  |  |
| American Indian or Alaska Native | 418 (0.3) | 193 (0.3) | 130 (0.2) | 69 (0.3) | 26 (0.3) |
| Asian | 25 957 (17.3) | 11 524 (17.3) | 9153 (17.2) | 3717 (17.3) | 1563 (17.7) |
| Black or African American | 8756 (5.8) | 3949 (5.9) | 3029 (5.7) | 1296 (6.0) | 482 (5.5) |
| Multiple recorded labels | 3880 (2.6) | 1623 (2.4) | 1466 (2.8) | 569 (2.7) | 222 (2.5) |
| Native Hawaiian or Other Pacific Islander | 2868 (1.9) | 1252 (1.9) | 1034 (1.9) | 431 (2.0) | 151 (1.7) |
| White | 61 184 (40.7) | 27 384 (41.0) | 21 663 (40.7) | 8551 (39.9) | 3586 (40.7) |
| Other | 44 161 (29.4) | 19 497 (29.2) | 15 633 (29.4) | 6401 (29.8) | 2630 (29.8) |
| Declined, unknown, or missing | 2971 (2.0) | 1312 (2.0) | 1088 (2.0) | 414 (1.9) | 157 (1.8) |
| **Ethnicity, No. (%)** |  |  |  |  |  |
| Hispanic or Latino | 41 761 (27.8) | 18 330 (27.5) | 14 785 (27.8) | 6113 (28.5) | 2533 (28.7) |
| Non-Hispanic or non-Latino | 106 391 (70.8) | 47 471 (71.1) | 37 680 (70.8) | 15 057 (70.2) | 6183 (70.1) |
| Declined, unknown, or missing | 2043 (1.4) | 933 (1.4) | 731 (1.4) | 278 (1.3) | 101 (1.1) |
| **Acuity, care, and workload at initial assignment** |  |  |  |  |  |
| ESI level 2, No. (%) | 41 485 (27.6) | 19 039 (28.5) | 14 398 (27.1) | 5722 (26.7) | 2326 (26.4) |
| ESI level 3, No. (%) | 108 710 (72.4) | 47 695 (71.5) | 38 798 (72.9) | 15 726 (73.3) | 6491 (73.6) |
| Prior laboratory result, No. (%) | 31 609 (21.0) | 13 354 (20.0) | 11 265 (21.2) | 4923 (23.0) | 2067 (23.4) |
| Arrival to rooming, median (IQR), min | 30 (13–76) | 28 (12–71) | 30 (14–75) | 33 (15–85) | 38 (17–93) |
| Other active patients, mean | 4.9 | 4.3 | 5.1 | 5.8 | 6.4 |
| ED census, mean | 72.3 | 71.1 | 72.0 | 74.9 | 76.8 |

ED indicates emergency department, ESI, Emergency Severity Index, and IQR, interquartile range. Columns give the number of other new patients assigned to the same attending in the preceding 30 minutes. Percentages use the total encounters in each column.
Records indicated male sex in 65 427 encounters (43.6%). In 33 (<0.1%), sex was recorded as another value, unknown, or missing. eTable 2 in the Supplement gives characteristics by staffing.
“Other” race is the source record label. Multiple recorded labels indicate more than 1 distinct entry. Unlinked records are counted as missing.
Active counts exclude the patient under observation and patients boarding after disposition. The ED census was missing for 3 encounters.

At assignment, 8817 encounters (5.9%) had 3 or more recent assignments. These had more other active patients (mean, 6.4 vs 4.3) and a longer wait for a room (median, 38 vs 28 minutes) than encounters with none. Overall, 58 876 encounters (39.2%) had 3 or more at some point.

### Disposition

Crude disposition rates were 33.1 per 100 patient-hours with no recent assignments and 22.3 with 3 or more. The adjusted 15-minute probability was 6.73% vs 6.23% (difference, −0.50 percentage points [95% CI, −0.69 to −0.31]) (Table 2). HRs were 0.957 for 1 assignment, 0.935 for 2, and 0.922 for 3 or more (95% CI, 0.892–0.954) (Figure 1). Comparing 3 or more with 2 gave an HR of 0.986 (95% CI, 0.950–1.023).

**TABLE 2.** Timeliness and Safety of Care With 3 or More Recent Assignments vs None.

| **Outcome** | **Encounters, No.** | **No recent assignments, %** | **≥3 recent assignments, %** | **Difference, points (95% CI)** |
|---|---|---|---|---|
| **Probability in the next 15 minutes, all eligible encounters** |  |  |  |  |
| **Disposition** | 150 195 | 6.73 | 6.23 | −0.50 (−0.69 to −0.31) |
| **Action after a result** | 128 733 | 25.47 | 22.55 | −2.92 (−3.39 to −2.46) |
| **Probability in the next 15 minutes, attending-only encounters** |  |  |  |  |
| **Disposition** | 30 511 | 7.36 | 6.43 | −0.93 (−1.34 to −0.50) |
| **Action after a result** | 25 546 | 21.59 | 18.11 | −3.48 (−4.55 to −2.41) |
| **Still waiting after the third assignment (matched)** |  |  |  |  |
| **No action after a result by 30 min** | 25 983 | 59.44 | 63.44 | 4.00 (2.99 to 5.02) |
| **No action after a result by 120 min** | 25 983 | 13.51 | 14.15 | 0.64 (−0.19 to 1.46) |
| **No disposition by 60 min** | 52 351 | 74.54 | 76.16 | 1.63 (1.04 to 2.22) |
| **No disposition by 120 min** | 52 351 | 50.62 | 51.16 | 0.54 (−0.26 to 1.34) |
| **Critical results** |  |  |  |  |
| **No action within 60 min** | 16 088 | 16.88 | 18.90 | 2.02 (−1.62 to 5.65) |
| **Safety after the third assignment (matched)** |  |  |  |  |
| **Return with admission within 72 h** | 29 627 | 2.32 | 2.40 | 0.08 (−0.19 to 0.34) |
| **Critical care within 24 h of admission decision** | 14 367 | 1.92 | 1.76 | −0.16 (−0.47 to 0.15) |
| **Death through day 7** | 52 105 | 0.41 | 0.45 | 0.04 (−0.03 to 0.11) |

ED indicates emergency department. Recent assignments are other new patients assigned to the same attending within 30 minutes. Action means the next order entered by an ED clinician, or disposition.
Rows for 15-minute probabilities use model-based estimates standardized over time with both exposure levels represented, with 95% CIs from 1000 bootstrap refits by attending. Matched rows count encounters followed from the third assignment. They compare observed outcomes with adjusted estimates at matched times and use simultaneous 95% CIs for waiting and percentile CIs for safety.
Critical result rows are adjusted risks from linear models with attending-clustered 95% CIs. Return with admission includes discharged patients, and critical care includes patients admitted to acute or intermediate care. Differences use unrounded estimates.

**FIGURE 1.**
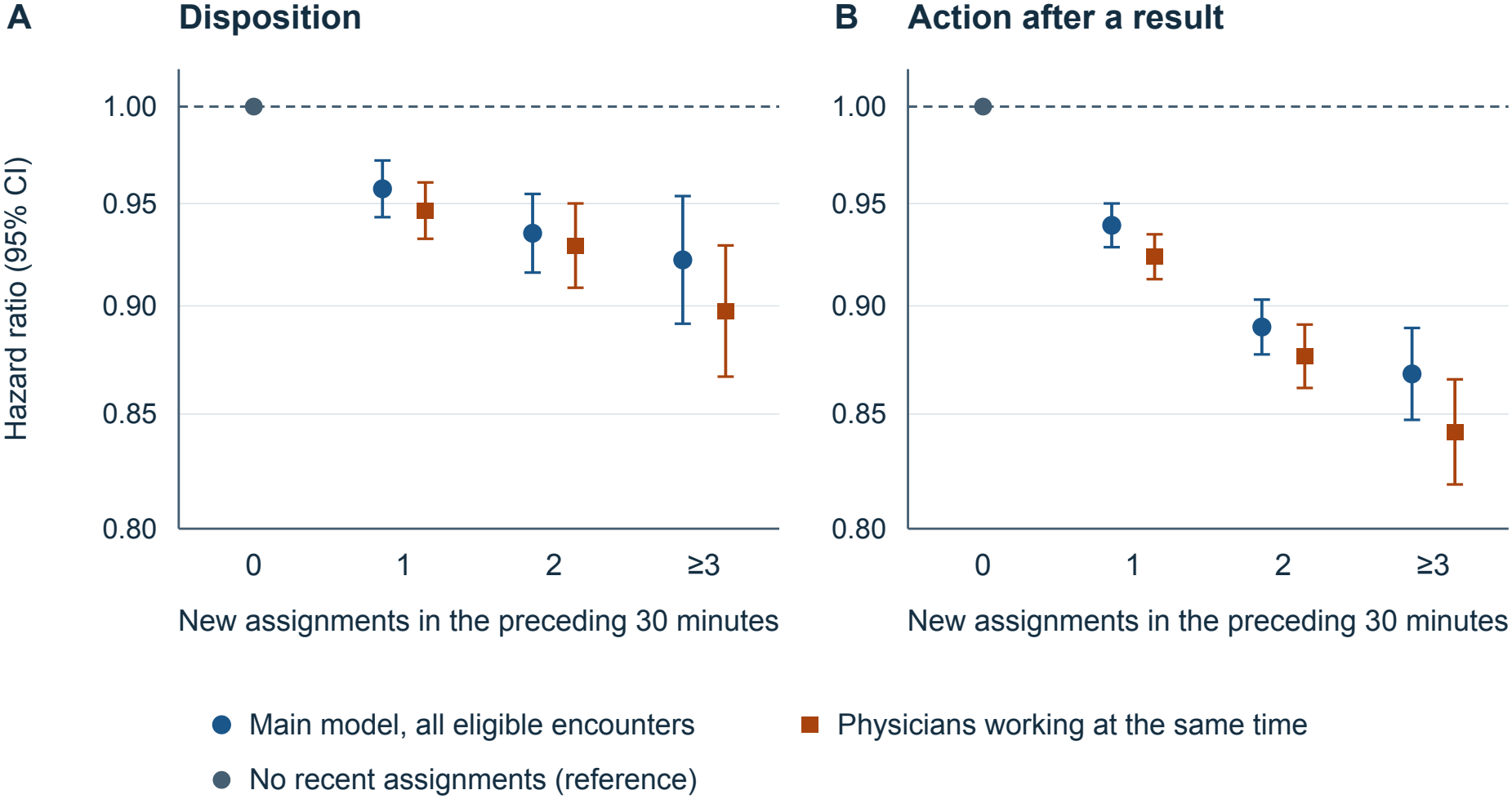
Recent Assignments and Rates of Disposition and Action After a Result. Points show adjusted hazard ratios vs no recent assignments for disposition (A) and for the next order entered by an emergency department (ED) clinician or disposition after a result posted (B). Circles show the main models in all eligible encounters. Squares show models that compare patients of different attendings within the same 15-minute period, fit to periods with at least 2 attendings at risk. Bars show 95% CIs. The axis is logarithmic.

### Physicians Working at the Same Time

Associations were slightly stronger among physicians working at the same time. For 3 or more recent assignments vs none, the HR was 0.898 (95% CI, 0.867–0.929) for disposition and 0.842 (95% CI, 0.819–0.866) for action after a result (eTable 10 in the Supplement).

### Orders or Disposition After Result Posting

Across 128 733 encounters, the adjusted 15-minute probability of an order or disposition after a result was 22.55% with 3 or more recent assignments vs 25.47% with none (difference, −2.92 percentage points [95% CI, −3.39 to −2.46]; HR, 0.868 [95% CI, 0.847–0.890]). The HR was 0.886 (95% CI, 0.857–0.915) when only the attending’s orders counted (eTable 6 in the Supplement).

Among 25 983 encounters with a result awaiting action at the third assignment, 4.00 more patients per 100 had no order or disposition at 30 minutes (95% CI, 2.99–5.02), 2.45 more at 60 minutes (95% CI, 1.28–3.61), and 0.64 more at 120 minutes (95% CI, −0.19 to 1.46) (Figure 2). When follow-up began at result posting, the difference at 30 minutes was 2.84 (95% CI, 0.81–4.87) (eTable 8 in the Supplement).

**FIGURE 2.**
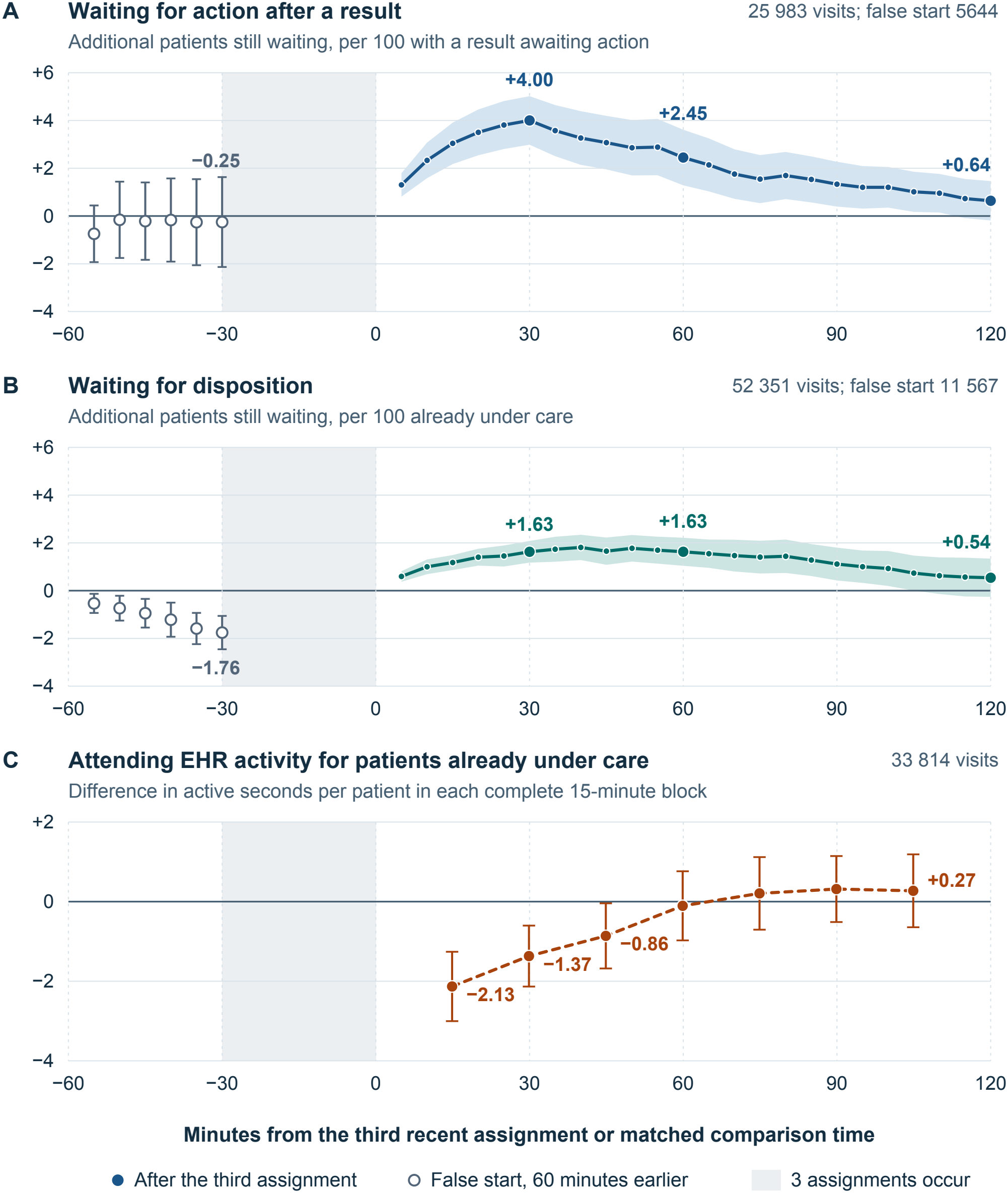
Waiting and Chart Activity Around the Third Recent Assignment. Panels A and B show additional patients still waiting per 100 vs adjusted estimates at matched times without recent assignments. Filled circles show follow-up from the third new assignment within 30 minutes (time 0). Open circles show a separate comparison from 60 to 30 minutes before time 0 during periods without new assignments. We reassessed eligibility at each start. Gray marks the 30 minutes containing the 3 assignments. Panel A shows the wait for the next emergency department clinician order or disposition among patients with a result awaiting action at each start (5644 encounters earlier and 25 983 at time 0). The separate analysis restricted to third assignments after quiet periods (4786 encounters) is reported in eTable 14 in the Supplement. Panel B shows the wait for disposition. Patients had spent ≥30 minutes under the same attending. Panel C shows differences in the original attending’s electronic health record (EHR) activity per patient at the mean midpoint of each complete 15-minute block. The first began a mean of 7.4 minutes after time 0. Shading and error bars show simultaneous 95% confidence intervals within each analysis.

In 30 511 attending-only encounters, differences were −0.93 percentage points (95% CI, −1.34 to −0.50) for disposition and −3.48 points (95% CI, −4.55 to −2.41) for action after a result (Table 2). The association with action was weaker with ED team involvement (HRs, 0.880 vs 0.780; *P* < .001 for interaction) (eTable 2 in the Supplement).

### Critical Results

Of 16 088 encounters with a critical result, 17.4% had no order or disposition within 60 minutes. This risk differed by 0.57 percentage points per additional assignment (95% CI, −0.18 to 1.33). The adjusted probability was 18.9% with 3 or more recent assignments (621 encounters) vs 16.9% with none (difference, 2.02 points [95% CI, −1.62 to 5.65]) (eTable 11 in the Supplement).

### Disposition and Safety After the Third Assignment

Among 52 351 matched encounters, 1.63 more patients per 100 still awaited disposition 60 minutes after the third assignment (95% CI, 1.04–2.22) and 0.54 more at 120 minutes (95% CI, −0.26 to 1.34) (Figure 2). Over 24 hours, mean time to disposition differed by 0.60 minutes (95% CI, −0.84 to 2.10) (eTable 9 in the Supplement).

Return with admission within 72 hours occurred after 2.40% of discharges with 3 or more recent assignments vs an adjusted 2.32% with none (difference, 0.08 percentage points [95% CI, −0.19 to 0.34]). Critical care (−0.16 points [95% CI, −0.47 to 0.15]) and death (0.04 points [95% CI, −0.03 to 0.11]) also did not clearly differ. Results were similar with 1 assessment per encounter (eTable 12 in the Supplement). Among new patients without a prior order, those assigned with 3 or more others waited 2.75 minutes longer for a first order or disposition than those assigned with none (95% CI, 1.31–4.19) (eTable 13 in the Supplement).

### Critical Results

Of 16 088 encounters with a critical result, 17.4% had no order or disposition within 60 minutes. This risk differed by 0.57 percentage points per additional assignment (95% CI, −0.18 to 1.33). The adjusted probability was 18.9% with 3 or more recent assignments (621 encounters) vs 16.9% with none (difference, 2.02 points [95% CI, −1.62 to 5.65]) (eTable 11 in the Supplement).

### Assignment Timing, Spacing, and Chart Activity

In the check from 60 to 30 minutes before the third assignment, differences in patients still waiting per 100 were −0.25 (95% CI, −2.13 to 1.63) for action after a result (5644 encounters) and −1.76 (95% CI, −2.45 to −1.06) for disposition (11 567 encounters) (Figure 2). Among 4786 encounters eligible after quiet periods, 2.94 more per 100 still awaited action 30 minutes after the third assignment (95% CI, 0.89–4.99) (eTable 14 in the Supplement).

In the full cohort, future assignments were associated with disposition (HR, 1.055 [95% CI, 1.044–1.065] for assignments 30 to 45 minutes later) and action after a result (HR, 0.963 [95% CI, 0.955–0.971] for 15 to 30 minutes later) (eTable 4 in the Supplement). With the 2-hour assignment total held fixed, the disposition HR for 3 or more vs 1 or 2 recent assignments was 0.988 (95% CI, 0.947–1.030).

The disposition HR was 0.899 (95% CI, 0.863–0.936) when we dated new patients by rooming. It was weaker when first chart activity (0.965 [95% CI, 0.929–1.003]) or rooming (0.980 [95% CI, 0.940–1.021]) also defined follow-up and active census. It was 0.904 in 2020–2023 and 0.944 in 2024–2025 (eTable 3 in the Supplement).

Each additional assignment in the preceding 15 minutes was associated with 2.56 fewer seconds of chart activity per established patient (95% CI, 2.30–2.81 fewer; mean, 16.97 seconds per 15-minute block) (Figure 3). Antibiotic ordering was slower with 3 or more recent assignments in exploratory cohorts, but administration did not clearly differ (eTable 15 in the Supplement). Safety outcomes among newly assigned patients appear in eTable 16 in the Supplement.

**FIGURE 3.**
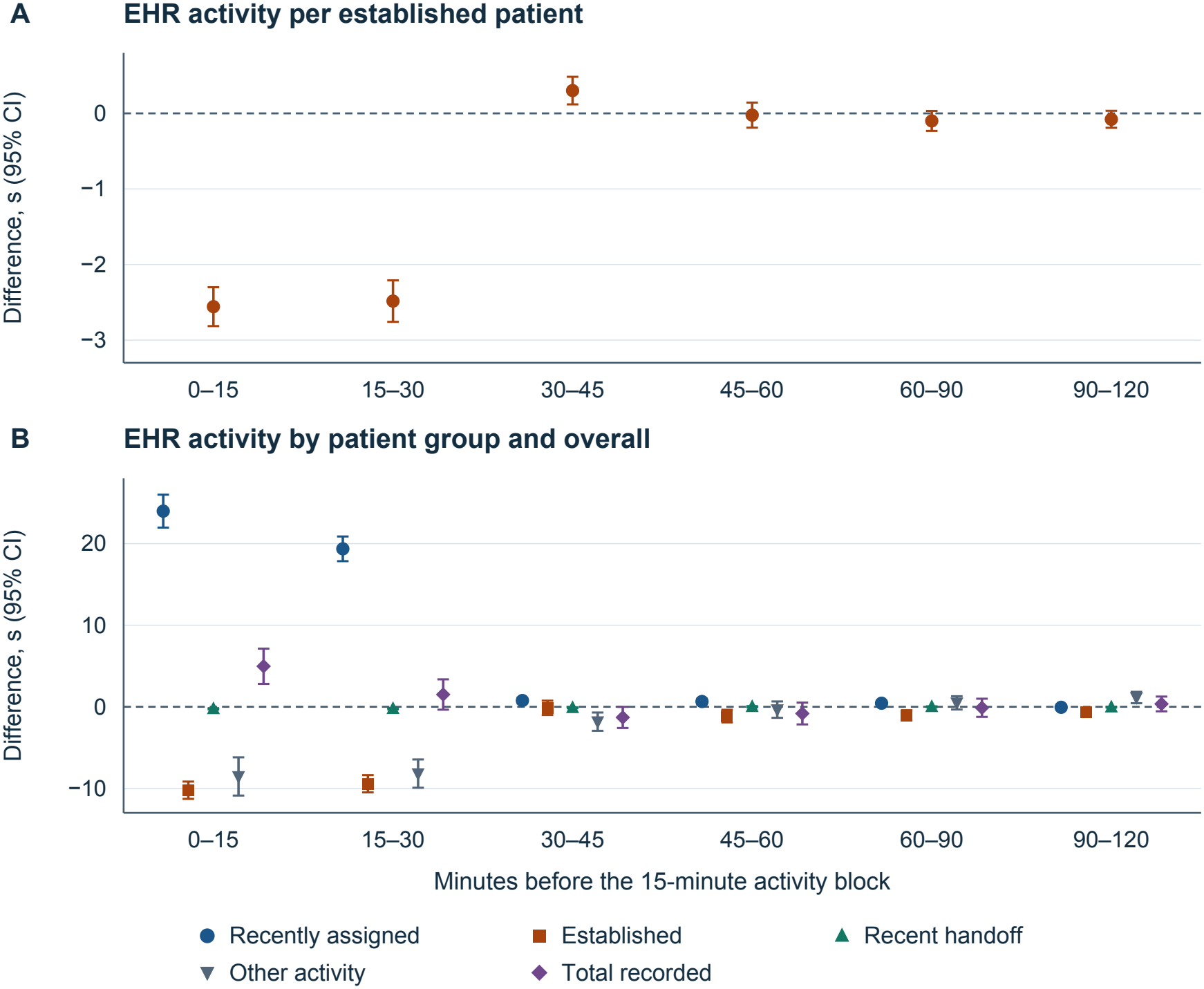
Recorded Electronic Health Record Activity During Scheduled Shifts. Points show adjusted differences in electronic health record (EHR) seconds per additional assignment in each preceding window. Bars show 95% CIs. Dashed lines mark zero. Panel A shows seconds per established patient (at least 30 minutes with the attending). Panel B shows totals for established patients, new assignments and handoffs within 30 minutes, all remaining activity, and overall activity. We classified patients at block start. Other activity includes all records that could not be linked to those 3 groups at that time.

## Discussion

Recent assignments were associated with small, short-lived differences in care for a physician’s other patients. For every 100 patients with a result awaiting action, about 4 more were still waiting 30 minutes after the third assignment. Differences in disposition and action diminished over 2 hours, with larger short-term differences for patients awaiting action. Prioritization, competing demands on attention, and residual confounding could each contribute. Time to disposition over 24 hours, returns, critical care, and death did not clearly differ.

Active patient counts capture the volume of work assigned to a physician but overlook its temporal distribution. Two physicians managing the same number of patients may face different demands depending on how recently those patients entered their care.

Our findings suggest that recent assignments provide complementary information about competing clinical demands, particularly when physicians have outstanding tasks for patients already under care. Assignment spacing itself, however, showed no clear association at equal 2-hour volumes, contrary to our hypothesis. More than half of the disposition association was present with a single recent assignment, and 3 or more did not differ clearly from 2.

Studies of batched assignment found longer stays among the batched patients themselves.^20,21^ In our study, both new and existing patients waited slightly longer.

Associations were slightly stronger among physicians working at the same time, suggesting that shared departmental conditions alone may not explain them. In quiet periods before the third assignment, we found no clear difference in waiting for action after a result. The comparisons could include different patients, and future assignments were associated with slower action in the full cohort, so confounding remains possible. The disposition finding is less certain. Fewer patients were still awaiting disposition at the end of the earlier comparison. Earlier decisions may eventually free capacity for new patients and leave a group less ready for disposition.

Findings for critical results were inconclusive. Physicians may protect the most urgent tasks, but the 95% CI included an increase of more than 5 percentage points in prolonged waits. These endpoints do not show that a result was missed or mismanaged.

The association with disposition persisted when we dated new patients by rooming but was weaker when first chart activity or rooming also defined follow-up. Team members may share tasks.^25^ Counting their orders did not weaken the association with action after results, so a shift in who entered orders is unlikely to explain it.

Chart activity shifted toward new patients. Physicians may have deferred tasks,^8–10,13,26^ or gaps may have narrowed simply because more patients still awaited a decision.

These findings do not support a specific limit on consecutive assignments. A trial could test whether prompting review of outstanding results after several new assignments improves timeliness without delaying new evaluations.

## Limitations

Urgency, nursing workload, and room availability may influence assignment timing and care, and the future-assignment results indicate residual confounding. We revised the primary population, broadened the post-result outcome, and specified additional analyses after reviewing the primary results. The length-of-stay restriction may exclude prolonged boarding.

Documentation may lag decisions, and orders may be unrelated to posted results. One investigator reviewed the imaging reports, and about 1 in 5 communicated findings did not need prompt action. Chart activity omits bedside care and conversations.

The first 2 assignments could influence which results still awaited action at the third. The earlier comparison covered only quiet periods. Comparison patients could later have 3 or more recent assignments, which may dilute differences in safety outcomes. We could not capture returns to other hospitals, and return admissions can reflect illness progression. These results do not establish that such periods are safe.

Repeat visits, handoffs, and shared conditions may induce correlations beyond attending clusters. Secondary comparisons were numerous. Local staffing and assignment practices may limit generalizability.

## Conclusions

Recent assignments were associated with small, short-lived differences in the timeliness of care for a physician’s other patients, most clearly when results awaited action. We found no clear differences in safety outcomes, and estimates for critical results were imprecise. Whether changing assignment timing improves care remains uncertain.

## Supporting information

Supplementary Methods, eTables, and eFigure

## Data Availability

The study used restricted individual-level health records. The authors cannot share patient-level records publicly. The corresponding author can describe access conditions for the analytic code, linkage specifications, and synthetic verification examples.

## Author Contributions

Carl Preiksaitis and Christian Rose conceived the study and obtained the data. Agnideep Aich, Liem M. Nguyen, and Carl Preiksaitis analyzed the data. All 6 authors interpreted the data and contributed to drafting and revising the manuscript.

## Data Access and Responsibility

Dr Preiksaitis had full access to all the data in the study and takes responsibility for the integrity of the data and the accuracy of the data analysis.

## Previous Presentation

The authors have not presented these findings previously.

## Use of Artificial Intelligence

OpenAI ChatGPT and Codex (GPT-6, GPT-6.1, GPT-6.2, and GPT-6.3, October–December 2026) and Anthropic Claude Opus 5.6 (December 25–27, 2026) helped us plan analyses, write and run code, check results, prepare tables and figures, and draft and edit the manuscript and supplement. We verified all AI-assisted content and take full responsibility for its integrity.

