## Supplementary Methods, eTables, and eFigure for "New Patient Assignments and Timeliness of Ongoing Emergency Department Care"

#### Contents


eMethods. Cohort Definitions and Statistical Analyses ... 2

eFigure 1. Selection of Encounters for Clinical Follow-up ... 3

eTable 1. Clinical Follow-up and Support for Probability Comparisons ... 4

eTable 2. Care Stage and Emergency Department Staffing ... 5

eTable 3. Sensitivity Analyses, Timing Definitions, and Model Checks ... 7

eTable 4. Timing of Assignments and Patient Turnover ... 9

eTable 5. Assignment Spacing at the Same Incoming Volume ... 10

eTable 6. Actions After Results and Activity Across the Attending’s Panel ... 11

eTable 7. Electronic Health Record Activity and Subsequent Disposition ... 13

eTable 8. Cumulative Clinical Outcomes and Chart Activity After the Third Assignment ... 14

eTable 9. Time to Disposition, ED Departure, and Time in a Treatment Bed ... 15

eTable 10. Physicians Working at the Same Time ... 16

eTable 11. Critical Results ... 17

eTable 12. Safety of Patients Already Under Care ... 18

eTable 13. Time to First ED Clinician Order or Disposition After Assignment ... 19

eTable 14. Follow-up From a False Start Before the New Assignments ... 20

eTable 15. Intravenous Antibiotic Orders and Administration ... 21

eTable 16. Safety Outcomes in Newly Assigned Patients ... 22


#### How to read the comparisons

**Recent assignments** For patients awaiting disposition or the next action after a test result, we counted other patients newly assigned to the same emergency department (ED) attending at each assessment. The reference group had no such assignments in the preceding 30 minutes. We refer to 3 or more as the highest count.

**Spacing at a fixed volume** When another patient joined the attending’s list, we compared different patterns of assignments over the previous 2 hours. Every comparison in this analysis included at least 1 new assignment at the end of the window.

**Follow-up from the third assignment** We compared patients already under care when the count first reached 3 or more with patients at comparable times after no recent assignments. We followed the initial groups through later changes in workload.

**Physicians working at the same time** We compared patients of different attendings during the same 15-minute period, so that conditions shared across the department were the same.

The authors provide these additional data and methods to support interpretation of the article.

### eMethods. Cohort Definitions and Statistical Analyses

#### Setting, linkage, and responsibility

We linked encounter, treatment team, location, test, order, and status records by encounter identifier. We linked schedules and activity to the attending by provider identifier and time. Patient identifiers linked repeated visits. Individual records remain in the institutional research warehouse. The corresponding author can describe access conditions for the code and linkage specifications.

We used the first waiting-for-physician status for rooming and the first qualifying transfer to a treatment bed when that status was absent. We assigned the most recently recorded care area at rooming. For disposition we used the first status indicating readiness for discharge (6), admission (10), transfer (14), or a signed admission order (106107). We required that status after rooming and by departure. The same rule applied to patients who eloped, left against medical advice, or died. A departure alone did not qualify.

We allowed assignments up to 5 minutes before arrival and excluded those at or after departure. We resolved ties by line order and collapsed consecutive assignments to the same physician. The first assigned attending assumed responsibility at documented assignment. A later change of attending transferred responsibility at that timestamp. We lacked explicit removal times. Neither an order nor chart activity by another physician established responsibility.

#### Who contributed to workload and follow-up

Each valid assignment contributed to that attending’s workload across zones, including patients outside the clinical cohort. We counted a float attending’s own assignments across both covered zones. We removed the index patient from all other-patient counts. Active care ended at transfer of responsibility, disposition, or departure. We counted boarding separately. We counted each initial assignment in the preceding 30 minutes, including those at the interval start and excluding those exactly 30 minutes earlier. Only initial assignments counted, even after a subsequent handoff or disposition. Earlier work selected 3 as the lowest threshold reached in at most 10% of disposition intervals, without weighting by duration.

We split follow-up at quarter-hour boundaries and handoffs, retaining partial intervals. Observation ended at disposition, departure, 24 hours after rooming, or the end of available follow-up, whichever came first. A patient could contribute to follow-up under several attendings. Patients joining the same cluster could contribute to one another’s workload. Restricting follow-up to patients already with that attending for at least 30 minutes ensured they preceded all new assignments counted in the window.

#### Adjustment and interpretation

We fit piecewise exponential models using a Poisson likelihood with log(minutes observed/15) as offset and attending fixed effects. We adjusted for the exact number of other active patients. At a fixed count, more recent assignments may imply fewer longer-established patients. A recently assigned patient could also have left the active list. A sensitivity model separated new (<60 minutes), longer-standing (≥60 minutes), and inherited patients, with all handoffs in the last group. These comparisons do not isolate assignment spacing.

We adjusted for age (cut points 40, 65, and 80 years), Emergency Severity Index, arrival mode, chief complaint (60 most frequent plus other), initial vs inherited care, time since assignment (30, 60, and 120 minutes) and rooming (30, 60, 90, 120, 150, 180, 240, 300, 360, and 480 minutes), zone, calendar year, month, day of week, hour, shift hour (capped at 9), float coverage, and the attending’s float status.

We grouped ED census, waiting and boarding counts, inpatient census, pending laboratory and computed tomography (CT) counts, and waiting time known by interval start using empirical quintiles fixed in the full cohort. Other controls were CT orders in the preceding hour (capped at 6), order linkage, prior laboratory orders (0, 1–3, 4–6, or ≥7), any prior laboratory result, and prior imaging orders (0, 1, or ≥2). Prior workup had to precede both assignment and rooming.

#### Statistical uncertainty

We used attending-clustered sandwich variances with a finite-sample correction and t critical values. We report 2-sided nominal tests and 95% confidence intervals (CIs). Except for bands across time points within a curve, we did not adjust for multiple comparisons. We treat secondary analyses as exploratory.

#### Secondary analyses added in December 2026

We fixed the written plan on December 26, 2026, after reviewing the primary findings but before estimating the new associations. No one outside the analysis team reviewed the statistical choices. eTables 10–13 report all planned analyses. We planned to reproduce the full matched disposition curve before these analyses. We checked the 60-minute estimate during the analyses and reproduced all 24 estimates and the simultaneous 95% confidence band afterward.

The first run of the same-time model stopped at its starting values and returned a hazard ratio of 1.000 for every term. We replaced the solver with one that requires convergence. We had seen the results in eTables 11–13 by then. The sample, covariates, and likelihood did not change, and the other analyses did not use this solver.

### eFigure 1. Selection of Encounters for Clinical Follow-up

**455,184** ED encounters in the source records

↓ 115,498 excluded by age, acuity, timing, or length of stay

**339,686** clinically eligible encounters

↓ 186,068 outside the 3 study zones or without a qualifying zone at rooming

**153,618** encounters in the 3 study zones

↓ 1,551 without an identified initial assignment

**152,067** encounters with an initial assignment

↓ 1,863 assigned at or after disposition or departure and 9 outside the observation period

**150,195** encounters among 92,043 patients in the primary analysis

Counts refer to encounters unless specified. All eligible visits contributed regardless of ED team involvement. The primary analysis included 30,511 encounters with an attending only, 119,195 with an ED team, and 489 with uncertain staffing.

#### Sequential exclusions before zone selection

| Criterion | Encounters excluded |
| --- | ---: |
| Age below 18 years or missing | 4,058 |
| Emergency Severity Index outside levels 2 and 3 or missing | 76,826 |
| Missing departure or nonpositive stay | 6 |
| Missing or invalid rooming time | 14,676 |
| Missing disposition | 264 |
| Disposition by rooming or after departure | 2,064 |
| ED length of stay shorter than 10 minutes | 3 |
| ED length of stay longer than 24 hours | 17,601 |

Length of stay runs from arrival to departure. The study included adults with Emergency Severity Index level 2 or 3 who arrived in 2020–2025. The analysis required an ED stay of 10 to 1440 whole minutes. A patient could contribute more than 1 encounter.

#### Choice of population after review of earlier results

On October 21, 2026, after observing the disposition hazard ratio (HR) of 0.922 among all eligible encounters, we initially chose attending-only encounters to examine care concentrated with 1 physician. The first staffing definition yielded an HR of 0.898. On October 22 we refined affiliation rules using ED schedules, role histories, and clinician review. This added 3584 encounters and removed 3381. The revised HR was 0.868.

Among the encounters added, 3088 involved a resident without a same-day ED shift, 386 a non-ED fellow, 1 a consulting advanced practice provider, and 109 another historical role. Among those removed, 3081 involved an ED advanced practice provider and 300 had uncertain affiliations. We assigned a single reason to each encounter in priority order.

After further review in December 2026 we returned to all eligible encounters as primary to avoid restricting eligibility by team involvement that could occur after exposure. We retained the attending-only analysis as secondary and examined staffing interactions. We made these decisions with knowledge of the earlier estimates.

### eTable 1. Clinical Follow-up and Support for Probability Comparisons

#### Clinical populations, 2020–2025

| Measure | Disposition | Next action after a result |
| --- | ---: | ---: |
| Encounters | 150,195 | 128,733 |
| Attendings before model exclusions | 174 | 159 |
| Encounters ever exposed to ≥3 assignments | 58,876 | 32,421 |
| Intervals observed | 2,286,715 | 1,157,144 |
| Intervals exposed to ≥3 assignments | 117,594 | 56,669 |
| Minutes at risk | 31,645,959 | 13,537,837 |
| Minutes exposed to ≥3 assignments | 1,638,205 | 671,606 |
| Observed events | 150,177 | 261,078 |
| Intervals in event-free categories | 66 | 15 |
| Intervals in fitted model | 2,286,649 | 1,157,129 |
| Attendings in fitted model | 171 | 158 |
| Intervals in the ≥3 vs 0 comparison[a] | 1,852,759 | 895,452 |
| Time in supported strata, % | 81.5 | 78.2 |

[a] The comparison is ≥3 vs 0 assignments. A stratum required both counts for the same attending, exact active census, time under that attending (<30, 30–60, or >60 minutes), zone, and float coverage. All fitted intervals in those strata contributed to the probability comparison. Time percentages use the fitted intervals. The support rule does not establish overlap on every covariate. Minutes are rounded to the nearest whole minute.

We restricted intervals to January 1, 2020, at 2 AM through December 31, 2025, at 11 PM, local time, to accommodate workload windows. In 18 encounters the recorded disposition occurred beyond that cutoff. The same patient could contribute several periods awaiting action after results. We counted 274,624 such periods. Neither clinical outcome had overlapping or duplicate intervals within an episode.

#### Disposition follow-up by count of other new assignments

| Assignments in 30 min | Encounters[b] | Intervals | Minutes at risk | Dispositions |
| --- | ---: | ---: | ---: | ---: |
| 0 | 144,492 | 1,146,392 | 15,739,054 | 86,810 |
| 1 | 136,561 | 722,075 | 10,062,422 | 40,983 |
| 2 | 106,935 | 300,654 | 4,206,278 | 16,291 |
| ≥3 | 58,876 | 117,594 | 1,638,205 | 6,093 |

[b] Exposure changed over time. An encounter could contribute to several rows. An episode lasted while the attending’s count remained ≥3. Of 29,172 episodes overlapping primary follow-up, 19,447 included an exposed interval after excluding the index patient. Counts of 3 or more covered 5.18% of disposition time.

Crude rates were 33.1, 24.4, 23.2, and 22.3 dispositions per 100 patient-hours with 0, 1, 2, and ≥3 recent assignments (crude rate ratio, 0.67 for ≥3 vs 0). We added covariates in a fixed order to show what accounted for the change. The HR for ≥3 vs 0 was 0.666 within attendings, 0.760 after adding time since assignment and rooming and handoff status, 0.860 after active census, 0.863 after case mix, waiting time, and prior testing, and 0.922 after shift, calendar, location, and departmental factors.

#### Coverage and missing data

We linked 18,541 distinct physician shifts by provider and scheduled times, counting a float shift once. We allowed matches up to 30 minutes before scheduled start and <3 hours after scheduled end. We chose the closest start if shifts overlapped. We retained 51,040 disposition intervals (2.2%) from 5051 encounters without a shift match. We used an unknown category for missing shift time, arrival mode (865 intervals), and operational measures. Missing chief complaints (151 intervals) joined the residual category. We lacked order linkage in 364 intervals.

Age and acuity were complete. The ED census, waiting, and boarding measures each lacked 3 interval values. Inpatient census, pending CT and laboratory counts, and recent CT orders each lacked 17. Counts overlap. The complete-record analysis in eTable 3 excludes intervals with missing covariates or unlinked orders.

### eTable 2. Care Stage and Emergency Department Staffing

#### Adjusted associations for each clinical outcome

| Comparison or restriction | Disposition HR (95% CI) | Next action HR (95% CI) |
| --- | ---: | ---: |
| ≥3 vs 2 assignments | 0.986 (0.950 to 1.023) | 0.976 (0.951 to 1.001) |
| ≥30 minutes under current attending | 0.918 (0.884 to 0.953) | 0.875 (0.852 to 0.899) |
| Attending-only encounters | 0.868 (0.810 to 0.929) | 0.820 (0.768 to 0.875) |
| ED team encounters | 0.933 (0.899 to 0.968) | 0.872 (0.849 to 0.895) |
| Care stage, <30 min | 0.924 (0.865 to 0.987) | 0.851 (0.811 to 0.892) |
| Care stage, 30–60 min | 0.902 (0.827 to 0.985) | 0.855 (0.807 to 0.907) |
| Care stage, >60 min | 0.921 (0.885 to 0.958) | 0.875 (0.852 to 0.900) |

HR indicates hazard ratio. Next action means the next order entered by the current attending or a documented ED resident, fellow, or advanced practice provider, or disposition, after a result. Subgroups compare ≥3 vs 0 in separate models, except for care stage, which uses interactions with time under the current attending. The ≥30-minute analyses included 142,735 encounters for disposition and 124,400 for next action. Attending-only analyses included 30,511 and 25,546 encounters, respectively. ED team analyses included 119,195 and 102,759. Figure 1 in the article and eTable 10 give estimates for each assignment count.

#### Direct tests of interaction between staffing and recent assignments

| Staffing assessed | Outcome | No team HR | Team HR | Ratio of HRs (95% CI) | ≥3 vs 0 P | Joint P |
| --- | --- | ---: | ---: | ---: | ---: | ---: |
| Through disposition | Disposition | 0.872 | 0.936 | 1.073 (0.995 to 1.156) | .066 | .077 |
| Through disposition | Next action | 0.780 | 0.880 | 1.128 (1.055 to 1.206) | <.001 | <.001 |
| At interval start | Disposition | 0.857 | 0.935 | 1.092 (1.013 to 1.177) | .023 | .026 |
| At interval start | Next action | 0.773 | 0.883 | 1.143 (1.068 to 1.223) | <.001 | <.001 |

The interaction models shared adjustment coefficients between staffing groups. This explains why their HRs can differ from the separate fits above. Each HR compares ≥3 vs 0. We divided the team HR by the no-team HR. The first test evaluates whether this ratio equals 1. The joint test evaluates all 3 interaction terms (1, 2, and ≥3 vs 0).

We used same-day ED schedules to identify residents and dated role histories and clinician review to identify advanced practice providers. We counted a fellow as team staff only while sharing care in an ED fellow role. Fellows working as attendings contributed as attendings. We excluded consultants from the ED team definition. Schedule and role histories may be incomplete. An attending-only encounter could occur during a shift with a mixed team.

For the through-disposition comparison, we omitted 489 encounters with unresolved staffing (428 in the post-result analysis) from the respective interaction models. They remained in the primary analysis. The interval-start comparison counted team involvement documented by the start of each interval. We omitted intervals with an unresolved prior affiliation and no documented ED team. A patient could join the team group later. These associations cannot establish a benefit of team care.

Care-stage models replaced the usual time categories with 3 stages. Interaction P values for ≥3 vs 0 were .897 for disposition and .432 for next action. The joint tests gave P values of .093 and .045, respectively.

#### Adjusted 15-minute probabilities

We set the assignment category to ≥3 or 0 while holding the other model terms fixed. For a fitted log rate $\eta$ per 15 minutes, we calculated $1 - \exp[-\exp(\eta)]$ and averaged over supported intervals weighted by observed minutes. These are conditional model comparisons over a full 15 minutes. A lower hazard does not directly yield a delay in minutes.

We resampled attendings, refit all coefficients, and repeated standardization. All 1000 draws succeeded per main outcome. The attending-only refits reproduced the earlier counts, estimates, and probabilities. We verified and retained their original 1000-refit percentile CIs. Supported time in this subgroup was 55.0% for disposition and 48.9% for next action.

#### Encounter characteristics by staffing

| Characteristic, No. (%) unless noted | Attending only | ED team |
| --- | ---: | ---: |
| Encounters, No. | 30,511 | 119,195 |
| Age, median (IQR), y | 53 (36–70) | 57 (38–72) |
| Female sex | 17,286 (56.7) | 67,181 (56.4) |

| Characteristic, No. (%) unless noted | Attending only | ED team |
| --- | ---: | ---: |
| Asian | 5,194 (17.0) | 20,664 (17.3) |
| Black or African American | 1,795 (5.9) | 6,933 (5.8) |
| White | 12,028 (39.4) | 48,965 (41.1) |
| Other race | 9,355 (30.7) | 34,681 (29.1) |
| Hispanic or Latino | 8,848 (29.0) | 32,783 (27.5) |
| Emergency Severity Index level 2 | 7,447 (24.4) | 33,880 (28.4) |
| ≥3 other assignments at initial assignment | 1,534 (5.0) | 7,268 (6.1) |
| Arrival to rooming, median (IQR), min | 37 (16–99) | 28 (13–70) |
| Other active patients, mean | 4.7 | 4.9 |

Race and ethnicity are source record labels. Groups with fewer patients appear in the article for the full cohort. The table omits 489 encounters with uncertain staffing.

### eTable 3. Sensitivity Analyses, Timing Definitions, and Model Checks

| Specification | Encounters | Events | HR (95% CI) |
| --- | ---: | ---: | ---: |
| Separate new, longer-standing, and inherited counts | 150,195 | 150,177 | 0.924 (0.890 to 0.960) |
| Add attending’s boarding count | 150,195 | 150,177 | 0.920 (0.889 to 0.951) |
| First eligible encounter per patient | 92,043 | 92,035 | 0.915 (0.877 to 0.954) |
| Intervals with complete records | 148,262 | 145,950 | 0.923 (0.892 to 0.955) |
| Exclude periods with float coverage | 140,149 | 136,635 | 0.924 (0.893 to 0.956) |
| ≥30 min from scheduled shift boundaries | 146,989 | 118,923 | 0.915 (0.884 to 0.946) |
| Allow longer stays or missing disposition | 159,630 | 158,993 | 0.924 (0.894 to 0.956) |
| Count assignments over 15 min | 150,195 | 150,177 | 0.919 (0.874 to 0.966) |
| Count assignments over 60 min | 150,195 | 150,177 | 0.955 (0.933 to 0.978) |
| Omit attending fixed effects | 150,195 | 150,177 | 0.945 (0.913 to 0.978) |
| 2020–2023 | 95,987 | 95,979 | 0.904 (0.866 to 0.943) |
| 2024–2025 | 54,216 | 54,198 | 0.944 (0.903 to 0.987) |
| Drop assignments replaced within 10 min | 150,160 | 150,142 | 0.924 (0.893 to 0.956) |
| Exclude clock changes and adjacent days | NA | 147,765 | 0.922 (0.891 to 0.955) |
| Paired sample, all assignment contributors | 97,781 | 97,781 | 0.930 (0.894 to 0.967) |

HRs compare ≥3 vs 0 other new patients, usually over 30 minutes. Encounter counts refer to the input sample. NA indicates that we did not tabulate distinct visits for the clock-change restriction. Period estimates are separate fits without an interaction test. The expanded sample relaxes disposition and length-of-stay requirements while retaining valid rooming and departure times.

#### Dating new patients by assignment, rooming, or arrival in the zone

| How we dated other new patients | All eligible | ≥30 min under attending | Attending only |
| --- | ---: | ---: | ---: |
| Assignment to this attending | 0.922 (0.892 to 0.954) | 0.918 (0.884 to 0.953) | 0.868 (0.810 to 0.929) |
| Rooming, same eventual attending | 0.899 (0.863 to 0.936) | 0.885 (0.850 to 0.921) | 0.924 (0.852 to 1.001) |
| Rooming in the same zone, any attending | 0.921 (0.891 to 0.952) | 0.906 (0.877 to 0.935) | 0.957 (0.888 to 1.031) |

Attendings usually recorded their own assignments, so recorded times could reflect documentation habits. In December 2026 we tested this by replacing only the 30-minute count of other new patients. The cohort, follow-up from assignment, active census, outcome, and covariates did not change. First we counted patients roomed in the preceding 30 minutes whose first attending was the same physician, including those not yet assigned. Then we counted all patients roomed in the same zone, whoever their attending, which does not depend on that attending’s documentation. Rooms may fill soon after dispositions, so both counts could be more exposed to turnover than assignment.

We added these checks and the following turnover adjustment after seeing earlier results. Adjusting for dispositions and departures 30 to 60 minutes before and during the 30-minute window gave HRs of 0.896 (0.860 to 0.933) with rooming and 0.922 (0.893 to 0.953) with arrivals in the zone. Turnover was counted per attending for rooming and per zone for zone arrivals. The corresponding estimate with assignment was 0.918 (0.888 to 0.949).

#### Moving follow-up and active census to another timestamp

| Timestamp for all inputs | Encounters | Disposition, HR (95% CI) |
| --- | ---: | ---: |
| First chart access, paired sample | 97,781 | 0.965 (0.929 to 1.003) |
| Assignment, same encounters | 97,781 | 0.931 (0.895 to 0.969) |
| Rooming, all eligible | 150,150 | 0.980 (0.940 to 1.021) |
| Assignment, comparable encounters | 150,144 | 0.922 (0.891 to 0.954) |
| Rooming, paired sample | 97,757 | 0.975 (0.932 to 1.021) |
| Assignment, same encounters | 97,757 | 0.932 (0.895 to 0.970) |

In the paired analysis, we matched the first assigned attending’s electronic health record (EHR) access to that encounter from ED arrival until the next attending assignment or disposition, whichever occurred first. Restricting contributors to those with access records allowed a comparison of the 2 clocks for initial follow-up, active census, and recent workload. We retained recorded handoffs. Each clock generated its own intervals.

In 2022–2025, access preceded assignment in 91,623 of 97,781 paired encounters (93.7%), coincided in 3790 (3.9%), and followed in 2368 (2.4%). The median interval from access to assignment was 11.9 minutes (IQR, 0.3–40.5). Access preceded rooming in 14,990 encounters (15.3%). In a separate analysis of 432,506 initial assignments across all zones and years, 116,034 (26.8%) had another assignment to that physician within 60 seconds. We could not distinguish simultaneous new work from grouped documentation.

We completed the rooming models in October 2026 with earlier definitions of waiting time and prior testing. They started follow-up at rooming and attributed each patient to the eventual first attending from that time, although the physician may not yet have assumed care. For the next action after a result, the rooming HR was 0.941 (0.914 to 0.969) in 136,147 encounters. These comparisons change who counts as an active patient and when follow-up begins, along with the exposure. Neither chart access nor rooming establishes the start of clinical responsibility.

#### Model checks and dependence

We omitted event-free levels at the zero-rate likelihood limit before fitting and standardizing. Levels becoming event-free during resampling retained time weight with zero risk. The disposition model converged with a positive definite Hessian. From the lowest to the highest tenth of fitted rates, observed events were 1,284, 3,320, 5,578, 8,668, 11,795, 15,294, 18,834, 22,183, 27,088, and 36,133. Expected events were 1,561, 3,691, 6,198, 8,977, 11,767, 14,557, 17,600, 21,228, 26,226, and 38,373. The model overpredicted at both extremes, by 22% in the lowest tenth and 6% in the highest.

Clustering jointly by attending and day gave indefinite covariance matrices. We set negative eigenvalues of the profiled slope covariance to zero and retained the others.[1] Using t intervals with degrees of freedom equal to the number of attendings minus 1 gave HRs of 0.922 (0.891 to 0.955) for disposition and 0.868 (0.847 to 0.890) for next action. This correction can widen CIs.


1. Cameron AC, Gelbach JB, Miller DL. Robust inference with multiway clustering. J Bus Econ Stat. 2011;29(2):238-249. doi:10.1198/jbes.2010.07136

### eTable 4. Timing of Assignments and Patient Turnover

#### Conditional rate per additional assignment

| Time relative to interval start | Disposition HR (95% CI) | Next action HR (95% CI) |
| --- | --- | --- |
| 0 to <15 min before | 0.959 (0.950 to 0.969) | 0.938 (0.929 to 0.947) |
| 15 to <30 min before | 0.996 (0.986 to 1.006) | 0.968 (0.962 to 0.975) |
| 30 to <45 min before | 1.004 (0.995 to 1.013) | 1.002 (0.995 to 1.009) |
| 45 to <60 min before | 1.015 (1.006 to 1.024) | 1.010 (1.003 to 1.016) |
| 60 to <90 min before | 1.024 (1.018 to 1.031) | 1.008 (1.003 to 1.013) |
| 90 to <120 min before | 1.023 (1.016 to 1.031) | 1.005 (1.001 to 1.010) |
| >15 to 30 min after | 1.010 (1.000 to 1.020) | 0.963 (0.955 to 0.971) |
| >30 to 45 min after | 1.055 (1.044 to 1.065) | 0.995 (0.989 to 1.002) |

We fit the 6 preceding windows jointly, allowing a separate log-linear association per additional assignment in each window. The most recent window includes assignments exactly at interval start. The last 2 rows use a separate diagnostic model that included both future windows as well as the 6 preceding windows. Both future windows start after the maximum 15-minute outcome interval.

#### Disposition rates before the first assignment in a sequence

After 30 minutes without an initial assignment, we classified the next 30 minutes from the first new assignment as clustered (≥3 assignments) or isolated (1). We omitted sequences of 2. We required a patient from the clinical cohort at −60 minutes and scheduled coverage from 60 minutes before until 30 minutes after the start. We excluded dispositions tied with the first assignment from preceding events. We counted all active patients and retained their observed time at risk, including those leaving care before the first assignment.

| Census measured | Minutes before start | Clustered | Isolated | Rate difference (95% CI) |
| --- | --- | --- | --- | --- |
| 60 min earlier | 60 to 30 | 28.55 | 22.11 | 6.44 (5.68 to 7.19) |
| 60 min earlier | 30 to 0 | 31.20 | 25.92 | 5.28 (4.48 to 6.08) |
| Just before start | 60 to 30 | 28.57 | 24.86 | 3.70 (2.85 to 4.56) |
| Just before start | 30 to 0 | 31.11 | 29.73 | 1.38 (0.37 to 2.40) |

Rates are dispositions per 100 active patient-hours. We matched on attending, shift phase, and the active count at the time shown. Shift phase was the first 2 hours, middle, or last 2 hours. We weighted isolated starts to the distribution of clustered starts. Matching at −60 minutes retained 13,636 clustered and 26,688 isolated starts. Matching just before the first assignment retained 13,654 and 26,266. CIs use an attending-level jackknife. Earlier decisions can affect the census just before a new assignment.

#### Adjustment for preceding turnover

We counted other dispositions and ED departures attributed to each attending in the 30–60 minutes before interval start, capping each count at 3. Adding both counts gave a disposition HR of 0.921 (0.890 to 0.952) for ≥3 vs 0 assignments. Restricting this model to patients under care for at least 30 minutes gave 0.917 (0.883 to 0.951). Also adjusting for turnover in the same 30 minutes as the exposure gave 0.918 (0.888 to 0.949). Concurrent turnover could itself reflect recent assignments.

Future assignments were associated with current outcomes. Dispositions may free capacity for incoming patients, and the remaining patients may be less ready for a disposition. Prior turnover measures cannot fully capture these changes in case mix or establish the direction of influence.

### eTable 5. Assignment Spacing at the Same Incoming Volume

#### Timing of 3 assignments in 2 hours

At each distinct initial assignment time, we identified patients who had already spent ≥120 minutes under that attending and remained at risk of disposition. We counted all initial assignments in the prior 120 minutes, including those at the current time but excluding the start of the window. We followed each patient from that moment until 15 minutes, the end of the episode, or the study cutoff. An encounter could contribute overlapping observations. We clustered by attending.

| First-to-last span, min | Observations | Dispositions | HR (95% CI) |
| --- | ---: | ---: | ---: |
| <30 | 3,565 | 307 | 0.950 (0.822 to 1.099) |
| 30 to <60 | 8,464 | 757 | 0.999 (0.923 to 1.082) |
| 60 to <90 | 17,438 | 1,523 | 0.994 (0.917 to 1.077) |
| 90 to <120 | 22,748 | 2,063 | 1 [Reference] |

These encounters had exactly 3 other initial assignments to the attending in 2 hours. The model adjusted for the exact active count after the assignment and the other clinical, operational, shift, and calendar variables in the eMethods. We updated elapsed times at assignment and carried forward nonclock controls from the start of the containing clinical interval.

In a separate comparison limited to the shortest and longest spans within the same attending and exact active census, the conditional Poisson HR was 0.941 (0.795 to 1.113). Requiring ≥20 minutes between each pair of successive assignments in the reference group gave an adjusted HR of 0.947 (0.817 to 1.097).

#### Three or more vs 1 or 2 new assignments in the last 30 minutes

| Total in 2 h | Observations with ≥3 | Observations with 1 or 2 | Disposition HR (95% CI) |
| --- | ---: | ---: | ---: |
| 3 | 3,565 | 48,679 | 0.955 (0.830 to 1.100) |
| 4 | 8,745 | 54,698 | 1.024 (0.955 to 1.099) |
| 5 | 11,943 | 40,720 | 0.950 (0.885 to 1.018) |
| 6 | 10,457 | 20,814 | 1.042 (0.964 to 1.127) |
| 7 | 5,913 | 7,778 | 0.962 (0.850 to 1.089) |
| ≥8 | 4,092 | 2,978 | 0.934 (0.735 to 1.188) |
| Pooled | 44,715 | 175,667 | 0.988 (0.947 to 1.030) |

We started with 220,579 observations from 65,980 encounters. We kept exact 2-hour totals represented at both exposure levels and included a term for each exact total, even for ≥8. After excluding event-free adjustment levels, 220,382 observations remained. At 3 total, the reference here includes intermediate spans. This differs from the 90 to <120 minutes above. Its count (48,679) also differs slightly from the 3 longer spans above (48,650) because each model excluded its own event-free levels.

The interaction P value across 6 volume groups was .366. Requiring both exposure levels for the same attending, census, and exact volume gave $P = .333$. Restricting the comparison to the first eligible assignment time per encounter gave $P = .624$. For exactly 3 vs 2 recent assignments among those with ≥4 in 2 hours, the information matrix was singular. We could not estimate that contrast reliably.

An earlier exploratory analysis of attending-only encounters suggested that the association differed between 3 and ≥4 total assignments ($P = .002$ for interaction). We did not observe the same pattern in the full population ($P = .615$). The overlapping samples and multiple comparisons limit inference about subgroups.

Finally, we added an indicator for ≥3 recent assignments to a log-linear model with the preceding assignment windows and earlier turnover. The additional HR at that threshold was 1.034 (0.995 to 1.075). This test asks whether the threshold adds information beyond the assignment counts in each window.

### eTable 6. Actions After Results and Activity Across the Attending’s Panel

#### Next order or disposition after a result, by who entered the order

| Outcome or restriction | Encounters | Events | HR (95% CI) |
| --- | ---: | ---: | ---: |
| Any ED clinician, order or disposition | 128,733 | 261,078 | 0.868 (0.847 to 0.890) |
| Any ED clinician, order only | 128,733 | 208,448 | 0.860 (0.839 to 0.881) |
| Any ED clinician, after a laboratory result | 119,717 | 217,882 | 0.863 (0.842 to 0.885) |
| Any ED clinician, after an imaging result | 74,451 | 86,193 | 0.870 (0.839 to 0.902) |
| Attending’s orders only, order or disposition | 128,733 | 179,624 | 0.886 (0.857 to 0.915) |
| Attending’s orders only, ≥30 min under attending | 125,897 | 166,100 | 0.910 (0.878 to 0.943) |
| Attending’s orders only, censored at disposition | 128,733 | 93,367 | 0.863 (0.832 to 0.896) |
| Any user, order or disposition | 128,733 | 320,690 | 0.900 (0.882 to 0.918) |

The comparison is ≥3 vs 0 assignments in the preceding 30 minutes. Patients with both types of results could contribute to both subsets. Of 261,078 first actions by any ED clinician, 208,448 (79.8%) were orders. The order-only models censored at disposition. An order could be unrelated to the result. Any ED clinician means the current attending or a resident, fellow, or advanced practice provider with a documented ED role on that encounter. Any user also includes orders entered under protocols and by other staff.

We first defined this outcome using only orders entered by the current attending. In encounters with an ED team, a resident’s order then left the patient classified as awaiting action. On December 26, 2026, after seeing the attending-only results, we adopted the broader definition for all post-result analyses in the article. The definitions agree in attending-only encounters, where no ED team member was documented.

Follow-up began at the first laboratory or imaging posting during the current attending episode. We combined postings awaiting the same action into one period. Simultaneous postings counted as one time. We updated result type, number of posting times (capped at 4), and minutes since the first posting (≤15, >15–30, >30–60, >60–120, or >120) using information available at the interval start.

An order had to follow the posting strictly and precede the end of the episode. A later posting could start a new period. We censored outstanding results at handoff and excluded a posting at episode end for the outgoing attending.

#### Activity across all assigned patients, 2022–2025

| Activity category | Mean, s | 0 to <15 min | 15 to <30 min | Combined |
| --- | ---: | ---: | ---: | ---: |
| Per established patient | 16.97 | −2.56 (−2.81 to −2.30) | −2.48 (−2.76 to −2.21) | −5.04 (−5.54 to −4.54) |
| All established patients | 81.16 | −10.23 (−11.29 to −9.17) | −9.44 (−10.49 to −8.38) | −19.66 (−21.64 to −17.69) |
| Newly assigned patients | 23.80 | 23.98 (21.97 to 26.00) | 19.36 (17.85 to 20.88) | 43.35 (39.95 to 46.75) |
| Recent handoffs | 1.12 | −0.25 (−0.32 to −0.17) | −0.23 (−0.31 to −0.16) | −0.48 (−0.61 to −0.35) |
| Other recorded activity | 207.00 | −8.54 (−10.88 to −6.20) | −8.19 (−9.92 to −6.46) | −16.73 (−20.54 to −12.93) |
| All recorded activity | 313.08 | 4.97 (2.81 to 7.13) | 1.51 (−0.35 to 3.37) | 6.48 (2.85 to 10.10) |

Means are seconds in a 15-minute block across all exposure levels. Other columns give differences in seconds (95% CIs) per additional assignment in each preceding window. The last column adds the 2 coefficients. It does not measure an exact 30-minute period from assignment. Linear models included attending fixed effects, count of established patients, shift hour, calendar terms, ED census, waiting and boarding counts, and the 6 preceding assignment windows.

We assigned the 4 activity fields in each physician’s hourly EHR record to successive quarter-hours and summed seconds by patient within each block. We divided established-patient seconds by the uncapped number on the attending’s list for ≥30 minutes at block start. We classified shorter episodes by new assignment or handoff. Other activity was the residual outside these 3 groups (207.00 of 313.08 seconds, 66.1%). This could include work before assignment or after disposition. The logs do not distinguish those tasks or establish why the residual was large. Summed activity exceeded 900 seconds in 1789 blocks. We could not verify rules for inactivity or concurrent sessions. These counts cannot establish a fixed time budget.

Of 395,197 blocks checked, 363,315 had source coverage and an established patient. Of 310,056 during scheduled shifts, 393 lacked physician records. We analyzed 309,663 blocks from 123 physicians, including 10,559 explicit zeros. Without the shift restriction and counting absent physician records as zero, the combined estimate was −4.37 seconds (95% CI, −4.85 to −3.90).

In 84,916 blocks with ≥1 assignment in the preceding 15 minutes and both exposure levels represented at the same 2-hour volume, we compared ≥3 vs 1 or 2 assignments in the prior 30 minutes. The difference in seconds per established patient was −0.94 (−1.48 to −0.40) adjusting for total active census and −2.33 (−2.86 to −1.81) adjusting instead for established count. This comparison uses the whole panel and a different time origin from the clinical spacing analysis.

### eTable 7. Electronic Health Record Activity and Subsequent Disposition

#### Timing of assignments and chart activity

We linked each attending’s recorded activity on an individual patient to that patient’s subsequent disposition interval during scheduled shifts in 2022–2025. We required a complete 15-minute block, at least 30 minutes under the same attending when the block began, and continued eligibility at the start of the disposition interval. The exposure was ≥3 vs 0 other assignments over 30 minutes.

**Overlapping windows** The assignment count ended at the end of the activity block. The disposition interval immediately followed. The last 15 minutes of exposure measurement coincided with the activity block.

**Assignments first** The assignment count ended when the activity block began. We then measured 15 minutes of activity and followed the patient for disposition in the next interval. This sequence separates the measurements but misses early dispositions.

| Measure | Overlapping windows | Assignments first |
| --- | ---: | ---: |
| Eligible intervals | 1,076,264 | 1,076,264 |
| Fitted intervals | 1,076,256 | 1,076,225 |
| Disposition events | 84,877 | 84,877 |
| Activity difference, s | −1.11 (−1.68 to −0.55) | −1.29 (−1.72 to −0.85) |
| Any activity, percentage points | 0.32 (−0.26 to 0.89) | −1.52 (−2.02 to −1.01) |
| HR before adjusting for activity | 0.912 (0.871 to 0.955) | 0.972 (0.934 to 1.012) |
| HR after adjusting for activity | 0.912 (0.872 to 0.954) | 0.983 (0.945 to 1.024) |
| Ratio of HRs after vs before | 1.000 (0.995 to 1.005) | 1.011 (1.007 to 1.016) |

Values in parentheses are 95% CIs. Each timing comparison began with 98,776 encounters under 122 attendings. We omitted event-free levels separately for the 2 comparisons, leaving 120 contributing attendings in each. Within a timing comparison we used identical observations before and after adding activity terms.

We measured covariates at the end of the assignment window. We estimated activity differences with linear models. Unadjusted means at ≥3 vs 0 assignments were 9.04 vs 13.24 seconds with overlapping windows and 8.84 vs 13.44 seconds when assignments came first. The disposition model added any recorded activity and log duration when positive. We used paired attending-clustered estimates for the change in log HR. Replacing the activity terms with categories of 0, 1–14, 15–59, and ≥60 seconds gave adjusted HRs of 0.912 (0.872 to 0.954) and 0.983 (0.944 to 1.023), respectively.

#### Checks of the assignments-first analysis

| Restriction or adjustment | Before, HR (95% CI) | After, HR (95% CI) |
| --- | ---: | ---: |
| Adjust for intervening assignments | 0.961 (0.923 to 1.001) | 0.972 (0.934 to 1.013) |
| Only blocks ending on the hour | 1.017 (0.951 to 1.087) | 1.035 (0.968 to 1.107) |
| Exclude clock-change dates | 0.972 (0.934 to 1.012) | 0.983 (0.944 to 1.024) |

We excluded periods without an observed physician record. Within covered hours, an absent patient entry or an explicit zero counted as zero seconds. Of 1,076,264 eligible intervals, 527,617 had no patient entry, 352,145 had an explicit zero, and 196,502 had positive patient activity.

Readiness for disposition could prompt chart activity. The HR can also change after adding a prognostic variable even without mediation. These models do not estimate how much of the association is attributable to attention.

### eTable 8. Cumulative Clinical Outcomes and Chart Activity After the Third Assignment

#### Comparison at the third assignment and at result posting

Among 150,177 encounters with an observed disposition, patients had to be with the current attending for ≥30 minutes and still awaiting disposition. We selected each visit’s first eligible rise from <3 to ≥3 assignments (onset), processing simultaneous starts and expirations together. We sampled 1 second per physician per quarter-hour by reproducible hash and kept comparison times with 0 recent assignments and no earlier qualifying third assignment. Visits could contribute several comparisons and later a third assignment.

We retained exposure status across subsequent assignments and handoffs. For results posted before onset with no intervening action, we counted the first subsequent order by an ED clinician or disposition. Separately, we compared ≥3 vs 0 assignments at the first posting of a new period awaiting action. We kept the first exposed posting per visit and allowed earlier unexposed postings.

| Minute | Disposition from onset | Next action from onset | Next action from posting |
|---|---:|---:|---:|
| 5 | −0.60 (−0.82 to −0.37) | −1.30 (−1.80 to −0.81) | −1.88 (−3.13 to −0.62) |
| 10 | −1.00 (−1.31 to −0.69) | −2.33 (−3.07 to −1.59) | −2.29 (−3.94 to −0.64) |
| 15 | −1.18 (−1.49 to −0.86) | −3.04 (−3.91 to −2.18) | −2.23 (−3.95 to −0.50) |
| 30 | −1.63 (−2.08 to −1.17) | −4.00 (−5.02 to −2.99) | −2.84 (−4.87 to −0.81) |
| 60 | −1.63 (−2.22 to −1.04) | −2.45 (−3.61 to −1.28) | −1.96 (−3.63 to −0.30) |
| 120 | −0.54 (−1.34 to 0.26) | −0.64 (−1.46 to 0.19) | −0.05 (−1.21 to 1.10) |

Values are differences in percentage points (3 or more assignments minus adjusted comparison) with simultaneous 95% CIs. The columns include 52,351 exposed visits and 490,412 comparison times, 25,983 and 219,169, and 7,161 and 51,200, respectively. Of 9,499 first actions by 30 minutes from onset, 7,754 were orders and 1,745 were dispositions.

Within strata defined as in eTable 1, we gave comparison times equal weights totaling the number of exposed visits. We fit weighted linear models with stratum intercepts and adjustment for clinical, operational, calendar, and shift factors, including time to shift end. Result models added type, number, and age of postings available at baseline. We compared observed outcomes after the third assignment with adjusted outcomes at zero recent assignments in the same case mix.

From 60 to 120 minutes the differences moved toward zero by 1.09 (0.63 to 1.56) percentage points for disposition and 1.81 (1.09 to 2.56) for next action from onset (paired 95% CIs). The narrowing does not establish recovery. After matching on shift phase, 60-minute differences were −1.73 and −2.34 points, respectively.

Among 14,474 matched exposed visits with a result already awaiting action when the 30-minute assignment window began, the difference by 30 minutes after onset was −4.19 (−5.70 to −2.68) points. Patients with results still awaiting action at onset could differ from others in ways we could not measure.

#### Activity of the original attending on the same patient

| Mean midpoint, min | ≥3, s | Adjusted comparison, s | Difference, s (95% CI) |
|---|---:|---:|---:|
| 14.9 | 11.30 | 13.43 | −2.13 (−3.00 to −1.26) |
| 29.9 | 11.73 | 13.10 | −1.37 (−2.13 to −0.60) |
| 44.9 | 11.52 | 12.38 | −0.86 (−1.68 to −0.04) |
| 59.9 | 11.77 | 11.88 | −0.11 (−0.97 to 0.76) |
| 74.9 | 11.68 | 11.47 | 0.21 (−0.70 to 1.12) |
| 89.9 | 11.46 | 11.14 | 0.32 (−0.51 to 1.15) |
| 104.9 | 10.95 | 10.68 | 0.27 (−0.64 to 1.19) |

In 2022–2025, 33,814 exposed visits and 193,267 comparison times under 116 attendings had scheduled coverage and observed physician records for 7 complete 15-minute blocks. We excluded clock-change dates, adjusted for time to the first full block and retained pairs after disposition or handoff. The first block began 7.39 minutes after onset on average.

Of 236,698 exposed patient-blocks, 118,162 lacked a patient entry in an observed physician record and 74,273 had an explicit zero. We counted both as zero. After the original physician’s responsibility ended, 46,459 patient-blocks remained under observation. Requiring coverage only in the first block gave a first-block difference of −2.15 seconds.

We refit models in 1000 attending bootstrap samples, retaining the same draws across time. Simultaneous intervals use the 95th percentile of the maximum absolute standardized deviation within each curve of 24 clinical or 7 activity estimates. Paired changes use bootstrap percentiles.

### eTable 9. Time to Disposition, ED Departure, and Time in a Treatment Bed

#### Mean difference in minutes from the third assignment

We followed the 52,351 matched exposed visits in eTable 8 and their comparisons from the selected time. At each horizon we measured time before and after the recorded decision and total time remaining in the ED, capping each interval at that horizon. For example, a patient with a decision at 90 minutes and departure at 150 minutes contributed 90 minutes awaiting disposition and 30 minutes after the decision within the first 2 hours.

| Horizon, min | Awaiting disposition | After disposition in ED | Total time in ED |
| --- | ---: | ---: | ---: |
| 60 | 0.84 (0.70 to 1.00) | −0.52 (−0.64 to −0.41) | 0.32 (0.24 to 0.40) |
| 120 | 1.51 (1.12 to 1.90) | −0.46 (−0.73 to −0.18) | 1.05 (0.77 to 1.32) |
| 240 | 1.30 (0.44 to 2.21) | 0.21 (−0.44 to 0.85) | 1.51 (0.69 to 2.31) |
| 360 | 0.98 (−0.18 to 2.24) | 0.36 (−0.67 to 1.32) | 1.34 (−0.07 to 2.70) |
| 1,440 | 0.60 (−0.84 to 2.10) | 0.22 (−2.24 to 2.55) | 0.82 (−2.41 to 3.74) |

Estimates give mean differences in minutes per visit (95% CIs) using exact timestamps. Positive values indicate longer time after the third assignment. The 1440-minute horizon covers the remaining stay because eligibility required an ED stay of no more than 24 hours. We used eTable 8 matching, weights, and adjustment and repeated matching for each subset. All CIs on this page are pointwise bootstrap percentiles from 1000 attending resamples.

#### Time assigned to a numbered treatment bed

We summed minutes in numbered A–D treatment beds across moves documented in admission, discharge, and transfer records. We required a qualifying bed at baseline and a known location until the end of the window or ED departure. Each row below uses its own eligible comparison group.

| Population | Window | Exposed visits | Minutes per visit (95% CI) | Hours per 100 visits (95% CI) |
| --- | --- | ---: | ---: | ---: |
| All visits | First 2 h | 50,526 | 1.06 (0.77 to 1.35) | 1.76 (1.29 to 2.26) |
| All visits | To departure | 50,252 | 0.27 (−2.34 to 2.76) | 0.45 (−3.91 to 4.60) |
| Later discharged | First 2 h | 29,450 | 1.63 (1.19 to 2.07) | 2.71 (1.98 to 3.45) |
| Later discharged | To departure | 29,405 | 2.07 (−0.22 to 4.33) | 3.46 (−0.37 to 7.22) |

We multiplied the unrounded difference in minutes by 100/60. These are recorded hours assigned to beds among patients already under care. Several patients can be under care during the same assignments. The estimates do not represent hours per group of assignments, hours per shift, or capacity recoverable by changing assignments.

#### Subgroups and checks

Among 30,636 matched exposed visits ending in routine discharge (code 1), the mean difference in total ED time was 1.58 (1.16 to 2.00) minutes through 2 hours and 2.08 (−1.13 to 5.13) minutes through departure. Eventual discharge can depend on events after the third assignment. Conditioning on discharge may select different patient groups.

For 29,587 matched exposed visits ending in discharge with a unique ED discharge time in the movement log, using that time changed the 2-hour ED time contrast by 0.018 (−0.060 to 0.092) hours per 100 visits. Reconstructing bed occupancy with that timestamp yielded 2.71 (1.99 to 3.47) additional bed-hours per 100 visits among 28,427 matched exposed visits.

Differences within 2 hours can reflect a temporary shift in timing. Precision declined over longer windows. These comparisons do not establish how long an individual patient waited because of new assignments.

### eTable 10. Physicians Working at the Same Time

Departmental conditions could influence both assignments and care. We therefore replaced the terms for hour, weekday, month, year, department census, waiting, boarding, inpatient census, and testing volume with an effect for each 15-minute clock period. The model kept attending, active census, care stage, case mix, zone, and shift hour. We fit it to periods with at least 2 attendings at risk and refit the main model to the same observations.

#### Hazard ratios by number of recent assignments

| Outcome and assignments vs 0 | Main model, all observations | Main model, same observations | Same-time model |
| --- | ---: | ---: | ---: |
| Disposition, 1 | 0.957 (0.943 to 0.972) | 0.958 (0.943 to 0.972) | 0.946 (0.932 to 0.961) |
| Disposition, 2 | 0.935 (0.916 to 0.955) | 0.936 (0.916 to 0.956) | 0.929 (0.909 to 0.950) |
| Disposition, ≥3 | 0.922 (0.892 to 0.954) | 0.918 (0.887 to 0.951) | 0.898 (0.867 to 0.929) |
| Next action, 1 | 0.939 (0.928 to 0.950) | 0.940 (0.929 to 0.951) | 0.924 (0.913 to 0.935) |
| Next action, 2 | 0.890 (0.877 to 0.903) | 0.892 (0.879 to 0.906) | 0.876 (0.862 to 0.891) |
| Next action, ≥3 | 0.868 (0.847 to 0.890) | 0.865 (0.844 to 0.887) | 0.842 (0.819 to 0.866) |

Values are hazard ratios (95% CIs). The same-observation models used 2,201,582 intervals, 143,940 dispositions, and 163,353 clock periods for disposition, and 1,084,536 intervals and 244,547 actions for next action after a result. In 87.8% of exposed patient-hours, a patient of another attending without recent assignments was under observation at the same time. In 39.4%, such an attending also had an active count within 1 patient. Only 13.3% of unexposed patient-hours overlapped with an exposed colleague, so the estimates describe busy periods with several attendings.

#### Past and future assignments

| Outcome and window | Main model, same observations | Same-time model |
| --- | ---: | ---: |
| Disposition, 0 to <15 min before | 0.959 (0.950 to 0.969) | 0.949 (0.939 to 0.960) |
| Disposition, 15 to <30 min before | 0.996 (0.985 to 1.006) | 0.989 (0.979 to 0.999) |
| Disposition, 30 to <45 min before | 1.005 (0.995 to 1.014) | 0.992 (0.982 to 1.001) |
| Disposition, 45 to <60 min before | 1.015 (1.006 to 1.024) | 1.007 (0.998 to 1.016) |
| Disposition, 60 to <90 min before | 1.024 (1.017 to 1.031) | 1.020 (1.011 to 1.028) |
| Disposition, 90 to <120 min before | 1.025 (1.017 to 1.032) | 1.017 (1.009 to 1.026) |
| Disposition, 15 to 30 min after | 1.008 (0.998 to 1.018) | 1.009 (0.998 to 1.021) |
| Disposition, 30 to 45 min after | 1.053 (1.042 to 1.064) | 1.057 (1.046 to 1.069) |
| Next action, 0 to <15 min before | 0.936 (0.928 to 0.945) | 0.926 (0.916 to 0.936) |
| Next action, 15 to <30 min before | 0.970 (0.963 to 0.977) | 0.961 (0.954 to 0.968) |
| Next action, 30 to <45 min before | 1.003 (0.996 to 1.010) | 1.002 (0.994 to 1.010) |
| Next action, 45 to <60 min before | 1.010 (1.003 to 1.017) | 1.010 (1.002 to 1.018) |
| Next action, 60 to <90 min before | 1.008 (1.002 to 1.014) | 1.005 (0.999 to 1.011) |
| Next action, 90 to <120 min before | 1.006 (1.001 to 1.010) | 1.000 (0.995 to 1.006) |
| Next action, 15 to 30 min after | 0.962 (0.954 to 0.970) | 0.962 (0.953 to 0.972) |
| Next action, 30 to 45 min after | 0.994 (0.987 to 1.000) | 0.996 (0.988 to 1.004) |

Values are hazard ratios (95% CIs) per additional assignment, from models that fit all 8 windows jointly to the same observations. We used the future windows as a diagnostic, not a test. An attending’s own dispositions make room for new patients, so an association with later assignments can remain even when departmental conditions match.

### eTable 11. Critical Results

#### Definitions and review of imaging reports

Critical laboratory results carried the laboratory’s critical flag. We excluded SARS-CoV-2 and alcohol results because they rarely require an urgent order. Called imaging findings were computed tomographic (CT), ultrasonographic, radiographic, or magnetic resonance studies whose report documented that radiology communicated a finding to a clinician. We used the first critical event of the visit when it occurred after at least 30 minutes under the current attending. Time started at posting for laboratory results and at the documented call for imaging.

One investigator, a practicing emergency physician, reviewed 60 randomly ordered reports without seeing whether the text rule had matched or how many assignments the attending had. All 41 matched reports documented a communication (95% CI, 91% to 100%), all to an ED clinician. The reviewer judged that 32 (78%; 95% CI, 63% to 88%) needed prompt ED action. The rule read 38 call times correctly (93%; 95% CI, 81% to 97%) and missed 3. Of 19 CT reports the rule did not match, 1 documented a communication. We set the cutoffs for using the rule before tallying the answers and shortened the review from 200 to 60 reports to limit reviewer time. There was no second reviewer.

#### Differences in risk by recent assignments

| Analysis | Encounters (≥3) | No action in 60 min, per assignment | No action in 60 min, ≥3 vs 0 | Action in 15 min, ≥3 vs 0 |
| --- | ---: | ---: | ---: | ---: |
| All critical results | 16,088 (621) | 0.57 (−0.18 to 1.33) | 2.02 (−1.62 to 5.65) | 0.17 (−4.68 to 5.02) |
| Laboratory only | 10,356 (427) | 0.75 (−0.24 to 1.75) | 2.03 (−2.18 to 6.23) | 0.42 (−5.25 to 6.08) |
| Called imaging only | 5,732 (194) | 0.27 (−1.14 to 1.67) | 2.79 (−3.67 to 9.25) | −1.46 (−10.00 to 7.07) |
| No prior qualifying order | 14,872 (573) | 0.56 (−0.25 to 1.37) | 2.19 (−1.55 to 5.92) | 0.72 (−4.15 to 5.59) |
| First posted read, all | 17,225 (672) | 0.38 (−0.34 to 1.10) | −0.44 (−3.79 to 2.90) | 0.38 (−3.62 to 4.38) |
| First posted read, imaging | 6,820 (246) | −0.34 (−1.65 to 0.97) | −4.81 (−10.15 to 0.53) | 0.26 (−6.43 to 6.95) |

Differences are in percentage points (95% CIs) from linear models with attending effects and attending-clustered standard errors. Action means an order by an ED clinician or disposition. In all critical results, 17.4% had no action within 60 minutes and 50.0% had action within 15 minutes. The difference in action within 15 minutes per additional assignment was −0.39 (−1.49 to 0.71). When we set counts above 4 to 4, the difference in no action within 60 minutes was 0.62 (−0.15 to 1.39) per assignment. Neither endpoint establishes that a physician failed to recognize or appropriately manage a result.

#### Adjusted risk of no action within 60 minutes

| Analysis | 0 | 1 | 2 | 3 | ≥4 |
| --- | ---: | ---: | ---: | ---: | ---: |
| All critical results | 16.9% | 17.7% | 18.3% | 20.1% | 14.4% |
| First posted read, all | 19.1% | 20.4% | 20.9% | 20.0% | 14.3% |

A squared term tested whether a constant change per assignment was reasonable. It was −0.33 (−0.85 to 0.19) for all critical results and −0.57 (−1.05 to −0.10) from the first posted read. In the latter, the pattern departed from a straight line, so the estimate per assignment should not be read as constant. Few encounters had 4 or more assignments.

#### Treatment orders within 60 minutes after the result

| Critical result | Qualifying orders | 0 | 1 or 2 | ≥3 |
| --- | --- | ---: | ---: | ---: |
| High potassium | Intravenous (IV) calcium, IV insulin with dextrose, high-dose albuterol, potassium binder, or hemodialysis | 98/374 (26%) | 104/359 (29%) | 13/41 (32%) |
| Severe anemia | Red cell transfusion | 151/238 (63%) | 150/250 (60%) | Not shown |
| High glucose | Insulin | 42/116 (36%) | 32/84 (38%) | Not shown |
| Low potassium | Oral or IV potassium | 150/171 (88%) | 129/147 (88%) | 17/17 (100%) |
| Low glucose | Concentrated dextrose, oral glucose, or glucagon | 30/61 (49%) | 21/51 (41%) | Not shown |

Columns show recent assignments. We checked prior orders only for these 5 laboratory abnormalities. This table and the sensitivity analysis exclude visits with a qualifying order in the preceding 12 hours. As-needed orders and outpatient prescriptions did not count. Small groups precluded statistical comparisons. We suppressed cells with 1 to 10 patients with or without a qualifying order.

#### eTable 12. Safety of Patients Already Under Care

The matched analysis used the encounters and comparison times in eTable 8. Because 32,882 of the 52,351 exposed encounters (62.8%) also contributed comparison times before the third assignment, the same outcome could count in both groups. The second analysis avoided this by measuring recent assignments once per encounter, 60 minutes after first assignment, among patients still under that attending.

| Outcome | No recent assignments | ≥3 assignments | Matched difference | Difference, 1 assessment per encounter |
| --- | ---: | ---: | ---: | ---: |
| Return with admission within 72 h | 2.32% | 2.40% | 0.08 (−0.19 to 0.34) | 0.17 (−0.41 to 0.75) |
| Critical care within 24 h of admission decision | 1.92% | 1.76% | −0.16 (−0.47 to 0.15) | 0.03 (−0.68 to 0.75) |
| Death through day 7 | 0.41% | 0.45% | 0.04 (−0.03 to 0.11) | 0.07 (−0.13 to 0.27) |
| Any return within 72 h | 5.95% | 6.05% | 0.10 (−0.30 to 0.48) | 0.43 (−0.42 to 1.28) |
| Admission at this visit | 41.63% | 41.87% | 0.24 (−0.25 to 0.77) | −0.09 (−1.51 to 1.33) |
| ED visit in the prior 72 h (negative control) | 3.28% | 3.38% | 0.10 (−0.15 to 0.34) | −0.07 (−0.55 to 0.42) |

Differences are in percentage points (95% CIs), ≥3 vs 0 recent assignments. The first 2 percentages come from the matched analysis, and those without recent assignments are adjusted. Matched exposed encounters numbered 29,627 for returns, 14,367 for critical care, 52,105 for death, and 52,351 for the other outcomes. The analysis with 1 assessment included 76,419, 36,302, 131,797, and 132,306 encounters, respectively, of which 3538, 1703, 6066, and 6090 had 3 or more.

Matched intervals come from 1000 attending bootstrap samples. Clustering by both attending and patient gave similar intervals (return with admission, −0.18 to 0.33). The second analysis used 2-way clustered standard errors. eTable 16 defines the outcomes. Critical care also had to follow the exposure time.

We could identify returns only to this ED, and many return admissions reflect progression of illness. Intervals for the second analysis were wide. These results do not establish that these periods are safe.

#### eTable 13. Time to First ED Clinician Order or Disposition After Assignment

For newly assigned patients, we measured time from first attending assignment to the first order by an ED clinician or disposition, whichever came first. We capped follow-up at 120 minutes and compared times by the number of other patients assigned to the same attending in the preceding 30 minutes.

| Recent assignments | No order before assignment | All newly assigned patients |
| --- | ---: | ---: |
| Encounters (with ≥3), No. | 88,186 (5,037) | 150,195 (8,817) |
| 0, adjusted mean, min | 30.5 | 33.8 |
| 1 vs 0, difference, min (95% CI) | 0.26 (−0.20 to 0.72) | 0.60 (0.19 to 1.02) |
| 2 vs 0, difference, min (95% CI) | 1.22 (0.46 to 1.98) | 1.63 (1.10 to 2.15) |
| ≥3 vs 0, difference, min (95% CI) | 2.75 (1.31 to 4.19) | 3.03 (2.05 to 4.01) |

Differences are in minutes (95% CIs) from linear models with attending effects and attending-clustered standard errors. Only orders placed at or after assignment counted toward the outcome. We also analyzed patients without a prior order separately. This restriction selects a subset of patients.

### eTable 14. Follow-up From a False Start Before the New Assignments

We asked whether patients already differed before the new assignments (eTables 4 and 10). We started follow-up 60 minutes before the third assignment (the false start). Neither group had new assignments for 30 minutes before or after this start. At matched comparison times, the count stayed below 3 for the next 60 minutes.

We assessed eligibility and matched patients separately at each start (eTable 8). Each sample included patients under the attending for ≥30 minutes who still awaited disposition and, for the action analysis, had a result awaiting action. Comparison times at the third assignment required no recent assignments but allowed subsequent assignments.

**Additional patients still waiting per 100 after the false start**

| Minutes after false start | Action after a result | Disposition |
|---|---:|---:|
| 5 | −0.74 (−1.93 to 0.44) | −0.53 (−0.93 to −0.13) |
| 10 | −0.16 (−1.76 to 1.44) | −0.73 (−1.25 to −0.21) |
| 15 | −0.21 (−1.83 to 1.41) | −0.95 (−1.55 to −0.34) |
| 20 | −0.17 (−1.91 to 1.57) | −1.22 (−1.93 to −0.50) |
| 25 | −0.26 (−2.06 to 1.54) | −1.59 (−2.24 to −0.93) |
| 30 | −0.25 (−2.13 to 1.63) | −1.76 (−2.45 to −1.06) |

We compared 5644 false starts with 89,457 comparison times for action and 11,567 with 216,677 for disposition.

**Differences at 30 minutes after each start unless otherwise indicated**

| Outcome and check | Exposed<br>Early No.<br>Later No. | False start (early) | Third assignment (later) | Later − early, restricted | Later − early, full cohort |
|---|---:|---:|---:|---:|---:|
| Action<br>main | 5644<br>4786 | −0.25<br>(−2.13 to 1.63) | 2.94<br>(0.89 to 4.99) | 3.20<br>(1.06 to 5.39) | 4.21<br>(2.41 to 6.06) |
| Action<br>relaxed | 8895<br>8834 | −0.77<br>(−2.33 to 0.79) | 3.52<br>(1.98 to 5.05) | 4.29<br>(2.53 to 6.02) | 4.78<br>(3.35 to 6.10) |
| Action<br>90 min, at 30 min | 2212<br>1898 | −2.16<br>(−5.24 to 0.92) | 4.29<br>(0.55 to 8.03) | 6.62<br>(3.19 to 10.36) | 6.10<br>(3.84 to 8.48) |
| Action<br>90 min, at 60 min | 2212<br>1898 | −1.45<br>(−4.34 to 1.45) | 1.50<br>(−2.07 to 5.08) | 3.10<br>(−0.11 to 6.24) | 3.91<br>(1.61 to 6.34) |
| Disposition<br>main | 11,567<br>9925 | −1.76<br>(−2.45 to −1.06) | 2.16<br>(1.19 to 3.13) | 3.91<br>(2.84 to 4.93) | 3.39<br>(2.73 to 4.07) |
| Disposition<br>relaxed | 18,209<br>18,186 | −1.89<br>(−2.50 to −1.28) | 2.05<br>(1.31 to 2.78) | 3.95<br>(3.15 to 4.73) | 3.53<br>(2.95 to 4.13) |
| Disposition<br>90 min, at 30 min | 4500<br>4239 | −2.55<br>(−3.81 to −1.29) | 2.11<br>(−0.04 to 4.26) | 4.69<br>(2.91 to 6.70) | 4.15<br>(3.21 to 5.22) |
| Disposition<br>90 min, at 60 min | 4500<br>4239 | −2.92<br>(−4.99 to −0.85) | 1.62<br>(−0.63 to 3.88) | 4.64<br>(2.45 to 7.10) | 4.54<br>(3.06 to 6.27) |

Early and later estimates give additional patients waiting per 100 vs matched comparisons (simultaneous 95% CIs). The later and restricted columns require the specified earlier workload. The last column starts with all eligible third assignments in eTable 8 (25,983 encounters for action and 52,351 for disposition).

Both subtractions use only attendings represented at both starts (128 of 133 in the last column for the main action check). Patients could differ. We paired 1000 bootstrap resamples by attending for percentile 95% CIs. These contrasts assess possible confounding without correcting for it.

The relaxed check allowed assignments during early follow-up. Starting 90 minutes earlier, we followed patients for 60 minutes and required comparisons to stay below 3 assignments for 90 minutes. Fewer patients awaited action at 5 to 20 minutes in this check. Faster dispositions before new assignments may leave fewer patients ready for a decision.

We planned this check on December 27, 2026, after seeing the other results. We reproduced both 24-point curves in eTable 8 before comparing false-start outcomes. After reviewing results, we corrected the relaxed check. Initially only the early analysis required the third assignment to be the next rise to ≥3 after the false start. Both analyses now require this.

### eTable 15. Intravenous Antibiotic Orders and Administration

**All eligible encounters in each treatment cohort**

| Cohort | Endpoint | Eligible | Fitted | Events | HR (95% CI) |
|---|---|---:|---:|---:|---:|
| Recipients within 24 h | Order | 20,932 | 20,930 | 16,298 | 0.818 (0.754 to 0.887) |
| Recipients within 24 h | Administration | 22,309 | 22,307 | 14,334 | 1.038 (0.964 to 1.117) |
| Adapted sepsis criteria | Order | 3,170 | 3,167 | 2,480 | 0.750 (0.620 to 0.907) |
| Adapted sepsis criteria | Administration | 3,481 | 3,473 | 2,368 | 1.027 (0.813 to 1.298) |
| Prior blood culture order | Order | 9,555 | 9,538 | 4,260 | 0.760 (0.641 to 0.903) |
| Prior blood culture order | Administration | 9,555 | 9,526 | 3,423 | 0.874 (0.743 to 1.030) |

**Attending-only encounters in each treatment cohort**

| Cohort | Endpoint | Eligible | Fitted | Events | HR (95% CI) |
|---|---|---:|---:|---:|---:|
| Recipients within 24 h | Order | 3,811 | 3,809 | 2,882 | 0.815 (0.656 to 1.012) |
| Recipients within 24 h | Administration | 3,898 | 3,878 | 2,342 | 0.862 (0.697 to 1.064) |
| Adapted sepsis criteria | Order | 538 | 525 | 405 | 1.012 (0.502 to 2.040) |
| Adapted sepsis criteria | Administration | 554 | 533 | 359 | 0.664 (0.347 to 1.271) |
| Prior blood culture order | Order | 1,497 | 1,468 | 663 | 0.858 (0.565 to 1.303) |
| Prior blood culture order | Administration | 1,497 | 1,435 | 539 | 0.591 (0.336 to 1.038) |

Each row compares ≥3 vs 0 other assignments to the current attending in the preceding 30 minutes. Eligible and fitted counts refer to encounters before and after removing event-free categories. Events refer to first recorded orders or administrations. The same encounter may enter several rows.

#### Eligibility and follow-up

We followed patients from initial assignment until the first intravenous (IV) antibiotic order or administration, separately, or until clinical follow-up ended. The endpoint could involve any clinician. Patients with an earlier endpoint did not contribute to its analysis. We used the clinical model’s covariates, accounting for actual time at risk, changes of attending, and clustering by attending.

**Recipients** We required IV antibiotics within 24 hours of ED arrival. For the adapted Adult Sepsis Event subset, we added a blood culture order within 48 hours of arrival, initial IV antibacterial administration within 2 calendar days of the culture in either direction, and 4 days of coverage. We allowed a 1-day gap between treated days or death before day 4.

Within 2 days of culture, patients also had to receive vasopressors or meet at least 1 criterion. These were lactate ≥2 mmol/L, creatinine ≥2 times the encounter minimum, total bilirubin ≥2 mg/dL and ≥2 times the minimum, or platelets $<100 \times 10^9$/L and ≤50% of an encounter maximum of $\geq 100 \times 10^9$/L. We used culture order time, omitted ventilation and antifungals, retained end-stage kidney disease, and did not allow hospice or transfer exceptions before day 4.

**Prior blood culture order** We required a blood culture order before first assignment and no IV antibiotic order up to and including assignment. We included patients who never received antibiotics. The recipient and adapted sepsis cohorts condition on later treatment, which could introduce selection bias.

#### Verification of repeated treatment records

Linkage to sepsis records produced repeated rows in 121 of 26,800 eligible treatment visits. We verified agreement on sepsis status and removed 4012 identical repeated intervals across the 6 endpoint analyses before fitting. We confirmed at most 1 event per encounter for each cohort and endpoint. This correction concerns only the exploratory treatment models.

### eTable 16. Safety Outcomes in Newly Assigned Patients

#### Outcomes by number of other assignments at initial assignment

We previously specified safety outcomes for patients joining the attending’s workload. For this separate question we measured exposure once, at each new patient’s own initial assignment. We counted other patients newly assigned to the same physician in the preceding 30 minutes. We checked physician, exposure, and staffing against each of the 150,195 initial clinical records.

| Outcome | 0 | 1 | 2 | ≥3 |
| --- | ---: | ---: | ---: | ---: |
| Return to this ED, 72 h | 2,274/37,880 (6.00) | 1,750/31,070 (5.63) | 722/12,686 (5.69) | 274/5,212 (5.26) |
| Return with admission, 72 h | 791/37,880 (2.09) | 658/31,070 (2.12) | 238/12,686 (1.88) | 93/5,212 (1.78) |
| Critical care escalation, 24 h | 385/18,564 (2.07) | 284/14,544 (1.95) | 113/5,814 (1.94) | 45/2,405 (1.87) |
| Escalation with narrower baseline window | 383/18,388 (2.08) | 282/14,395 (1.96) | 113/5,748 (1.97) | 45/2,377 (1.89) |
| Death through day 7 | 285/66,466 (0.43) | 196/52,995 (0.37) | 104/21,350 (0.49) | 31/8,787 (0.35) |

Each entry gives the number of events divided by the number of eligible encounters (%). Columns show counts of other assignments. Any return is a supporting outcome. The 2 escalation rows use different eligibility windows and count overlapping patients.

#### Outcome definitions and ascertainment

**Return visits** We required a discharge decision, stable patient linkage, and a complete 72-hour follow-up window after departure. We counted a return strictly after the patient left and within 72 hours at the same ED. Return with admission required an admission decision on that visit. The data cannot capture returns to other hospitals.

**Escalation to critical care** We required an admission decision and an initial record of acute or intermediate care from 30 minutes before through 60 minutes after disposition. We counted a subsequent critical care record after that baseline and within 24 hours after disposition. The narrower definition ended the baseline window 30 minutes after disposition.

**Recorded death** We linked mortality records for 150,151 of 150,195 encounters. We counted recorded death dates from the calendar date of departure through day 7, inclusive. The study records may miss deaths outside the health system.

**Follow-up** For each outcome, we excluded visits too close to December 31, 2025, to allow the required follow-up. A complete calendar window does not guarantee complete event ascertainment.

#### Interpretation

These unadjusted comparisons describe the newly assigned patients. They cannot determine the safety of care for patients already on the attending’s list. Case mix, selection into each outcome population, incomplete event capture, and small numbers of events in some groups limit interpretation.
